# Artificial intelligence for cardiovascular risk assessments with incomplete data: prospective cohort study and external validation

**DOI:** 10.64898/2026.12.17.26370513

**Authors:** Seoyun Hong, Yeong Chan Lee, In-Shik Hong, Hoyoung Kim, Injeong Shim, Aman Kumar, Sanghyeon Park, Sanghoon Hong, Hyeonbin Jo, Seungho Yang, Hong-Hee Won

## Abstract

Cardiovascular disease (CVD) is the leading cause of death worldwide; however, its burden can be reduced through primary prevention. Although predictive assessment tools have been developed to calculate an individual’s CVD risk, they require complete data, which are often unavailable in practice. Therefore, we proposed an artificial intelligence architecture that predicts the 5-year CVD incidence from incomplete data and quantifies the uncertainty of each prediction. The model was developed using data from 475,781 UK Biobank participants and externally validated using data from 4,553 Korean Genome and Epidemiology Study participants. Our model achieved areas under the receiver-operating characteristic curve of 0.776 and 0.702 for internal and external validation, respectively, outperforming existing models in internal validation. Our model handles missing values by encoding them as a special token, thereby enabling predictions based on incomplete data without imputation. This allows our model to learn from incomplete records and leverage large-scale cohort data, while maintaining robust performance with limited variables. Its risk scores also stratified CVD incidence up to 10 years, and its uncertainty estimates identified participants for whom predictions were more reliable. Our model is publicly available and may help predict CVD risk in resource-limited settings such as low- and middle-income countries.

## Introduction

Cardiovascular disease (CVD) is the leading cause of mortality worldwide, accounting for approximately 19.8 million deaths in 2022 and representing 32% of all global deaths. Low- and middle-income countries (LMICs) account for more than 75% of CVD deaths.^1^ CVD negatively impacts the quality of life of patients and increases hospital costs.^2^ Therefore, implementing data-driven strategies for CVD prevention at national and individual levels is essential.

CVD results from the complex interplay of multiple risk factors, including physiological changes, environmental factors, and comorbid conditions. Many of these risk factors are modifiable, and cardiovascular risk can be reduced by their appropriate management,^3^ such as dietary habits, diabetes, and smoking. Predictive models have been used to support clinical decision-making by estimating an individual’s risk of CVD development.^4–6^ However, these models typically require a predefined set of variables, including laboratory measurements that may not be available in all clinical settings, particularly in LMICs.^7^

Traditional models either excluded samples with missing values from the analysis or estimated the unknown values using imputation.^8^ Imputation may not perform as intended when the patterns of missing data differ between model development and application.^9–11^ In contrast, Transformer-based artificial intelligence (AI) models^12^ can handle missing values by converting them to a special token. This allows the model to treat the missing state as valuable information and feed it directly as input. Such an approach can be implemented in data-limited environments, thus potentially addressing medical disparities. Moreover, quantifying the uncertainty of each prediction may help identify predictions that warrant cautious interpretation.^13,14^

In this study, we developed a robust AI framework to predict CVD with incomplete data (RAIC), a Transformer-based model that predicts the 5-year CVD incidence from physical measurements, blood and urine biomarkers, lifestyle factors (alcohol consumption, smoking, diet, sleep, and physical activity), self-reported medical conditions, morbidity, and medication use. RAIC encodes each missing value as a special token, which enables predictions from incomplete data without imputation, and quantifies the uncertainty of each prediction. RAIC outperformed existing models in internal validation and showed comparable discrimination in external validation without retraining, using an independent cohort from another country. It also maintained its performance in a simulated data-scarce setting with a limited set of variables, and its uncertainty estimates helped identify participants for whom predictions were more reliable. Furthermore, its risk scores stratified CVD incidence up to 10 years after baseline, and we quantified the contribution of each risk factor to its predictions.

## Results

### Characteristics of the study cohorts

We analyzed RAIC and comparative models using independent longitudinal cohorts from the UK Biobank (UKB) (n = 475,781) for model development and the Korean Genome and Epidemiology Study (KoGES) (n = 4,553) for external validation. In the UKB cohort, the average age was 56.8 years, 56.0% of individuals were female, 44.0% of individuals were male, and the predominant race was White (**Table 1** and **Supplementary Table 1**). In the KoGES cohort, the average age was 51.4 years, 52.6% of individuals were female, 47.4% of individuals were male, and all individuals were East Asian (Korean). The CVD incidence rates were 3.1% over 5 years in the UKB and 1.4% over approximately 6 years in the KoGES. Most clinical and demographic variables differed significantly between cohorts (**Supplementary Table 1**), indicating potential heterogeneity in population characteristics.

**Table 1.** Baseline characteristics of the study participants

|  | **UKB<br>(n = 475,781)** | **KoGES<br>(n = 4,553)** | ***P*** |
|---|---|---|---|
| Age | 56.8 ± 8.1 | 51.4 ± 8.4 | <0.001 |
| Sex |  |  | <0.001 |
| - Female | 266,325 (56.0%) | 2,397 (52.6%) |  |
| - Male | 209,456 (44.0%) | 2,156 (47.4%) |  |
| SBP | 137.7 ± 18.5 | 120.8 ± 18.0 | <0.001 |
| DBP | 82.3 ± 10.1 | 80.1 ± 11.2 | <0.001 |
| Waist circumference | 89.8 ± 13.3 | 82.6 ± 8.6 | <0.001 |
| Antihypertensives |  |  | <0.001 |
| - No | 383,183 (80.5%) | 4,076 (89.5%) |  |
| - Yes | 92,598 (19.5%) | 477 (10.5%) |  |
| 5-year incident CVD<sup>a</sup> |  |  | <0.001 |
| - Non-CVD | 460,973 (96.9%) | 4,489 (98.6%) |  |
| - CVD | 14,808 (3.1%) | 64 (1.4%) |  |

Continuous variables are presented as the mean ± standard deviation. Categorical variables are shown as counts and percentages. Full variable definitions are provided in Supplementary Table 11. Complete distributions of all study variables are provided in Supplementary Table 1. <sup>a</sup>In the KoGES, incident CVD was assessed at the follow-up examination conducted approximately 6 years after baseline. Abbreviations: CVD, cardiovascular disease; DBP, diastolic blood pressure; KoGES, Korean Genome and Epidemiology Study; SBP, systolic blood pressure; UKB, UK Biobank

### Model performance

In the full internal validation set (n = 95,156), RAIC achieved the highest area under the receiver-operating characteristic curve (AUROC) of 0.776 (95% confidence interval [CI], 0.768–0.784), compared to random forest (0.737; 95% CI, 0.728–0.746), XGBoost (0.753; 95% CI, 0.745–0.761), logistic regression (0.752; 95% CI, 0.744–0.760), Cox proportional hazards model (0.755; 95% CI, 0.747–0.763), and the Framingham Risk Score (FRS; 0.726; 95% CI, 0.718–0.735; **Fig. 1a**). To assess the effect of uncertainty-based abstention, we evaluated each model on the remaining samples after excluding participants whose predictions were identified as uncertain by RAIC. On the RAIC-defined retained set (n = 61,029), performance improved across all models and RAIC achieved the highest AUROC of 0.824 (95% CI, 0.815–0.832), followed by random forest (AUROC, 0.799; 95% CI, 0.790–0.808), XGBoost (AUROC, 0.806; 95% CI, 0.797–0.814), logistic regression (AUROC, 0.805; 95% CI, 0.796–0.813), the Cox proportional hazards model (AUROC, 0.807; 95% CI, 0.799–0.816), and the FRS (AUROC, 0.781; 95% CI, 0.772–0.790). In both evaluation sets, the differences between RAIC and each comparative model were statistically significant (all *P* < 0.001; **Supplementary Table 2**). Exclusion based on RAIC-defined uncertainty yielded significantly higher AUROCs than exclusion of an equal number of each comparative model’s own borderline predictions (**Supplementary Table 3**). In the external validation, RAIC also achieved the highest AUROC among the comparative models (0.702; 95% CI, 0.644–0.761), although its confidence interval overlapped with those of the other models (**Fig. 1b** and **Supplementary Table 2**). Consistent with the internal validation results, AUROCs increased across all models on the RAIC-defined retained set. The FRS showed the largest gain, with an AUROC that increased from 0.656 (95% CI, 0.591–0.721) to 0.756 (95% CI, 0.686–0.827). The observed CVD incidence increased across predicted risk percentiles, ranging from 0% in the lowest percentile to 21% in the highest percentile (**Fig. 1c**). Areas under the precision–recall curve (AUPRCs) and sensitivities at 90% specificity are shown in **Supplementary Table 2**. We also compared RAIC with guideline-recommended risk scores (pooled cohort equations [PCE], PREVENT, and SCORE2). RAIC outperformed these scores in the UKB and showed comparable performance to the PCE and SCORE2 in the KoGES (**Supplementary Table 4**). In terms of calibration, RAIC underestimated risk in the UKB and overestimated it in the KoGES (observed-to-expected ratios, 1.73 and 0.40, respectively). Logistic recalibration corrected both without affecting discrimination (**Supplementary Fig. 1**).

**Fig. 1.**
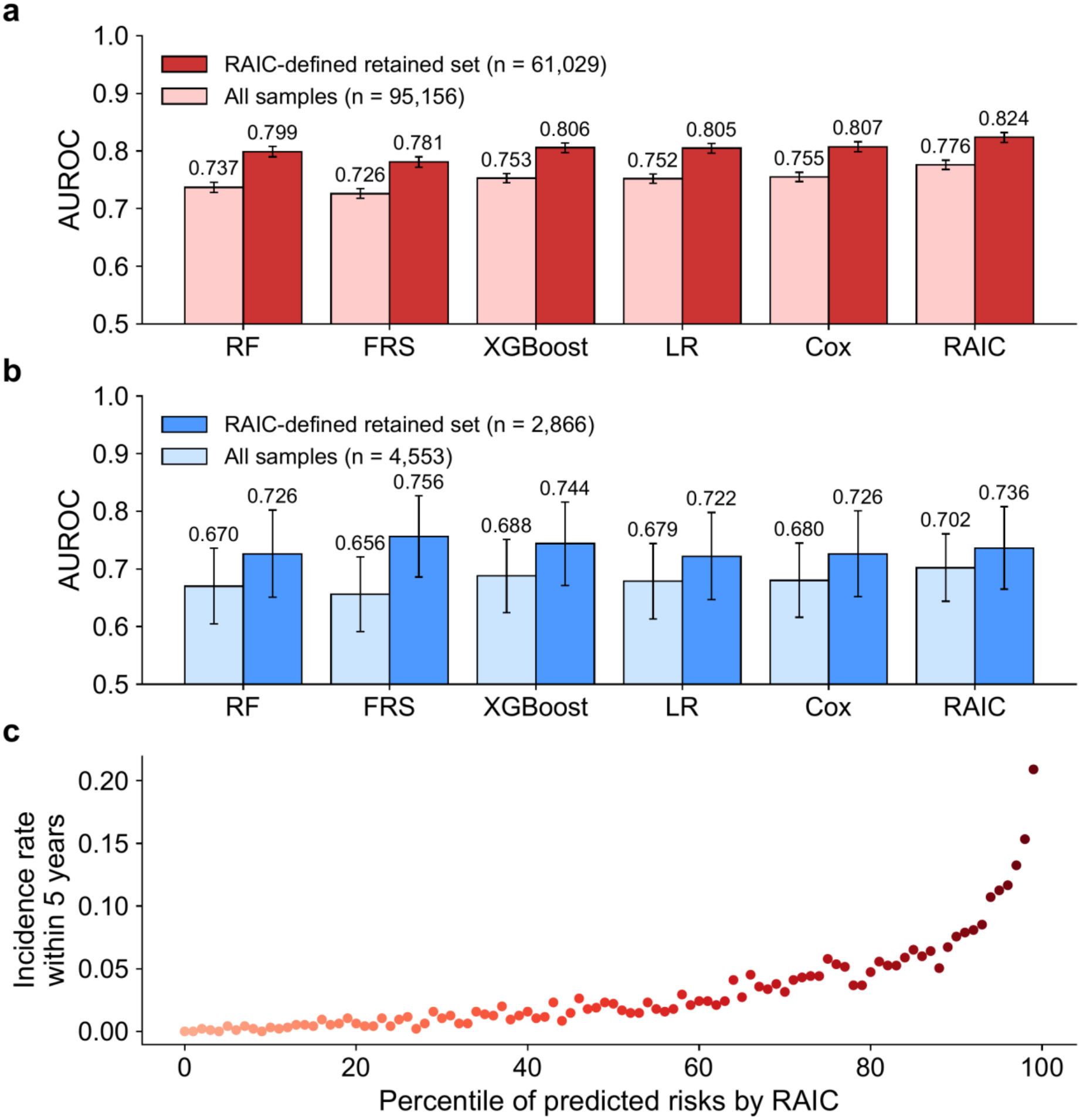
Model performance. (**a**) Bar plots showing the AUROC (95% CI) for each model in the internal validation (UKB test set). The x-axis indicates the model type. The y-axis indicates the AUROC. Error bars represent 95% CIs. Light red bars indicate performance on the full test set (n = 95,156). Dark red bars represent performance on the retained set after abstaining on uncertain samples using RAIC (n = 61,029). (**b**) Bar plots showing the AUROC (95% CI) for each model in the external validation (KoGES dataset). Light blue bars indicate performance on the full external set (n = 4,553). Dark blue bars represent performance on the retained set (n = 2,866). (**c**) Observed incidence rates across percentile groups of predicted risk in the UKB test set. The x-axis represents predicted risk divided into percentiles. The y-axis indicates the corresponding incidence rates within each group. Point color intensity reflects the predicted risk level, with darker shades indicating higher predicted risk. Abbreviations: AUROC, area under receiver-operating characteristic curve; CI, confidence interval; Cox, Cox proportional hazards model; FRS, Framingham Risk Score; KoGES, Korean Genome and Epidemiology Study; LR, logistic regression; RAIC, robust artificial intelligence framework to predict cardiovascular disease with incomplete data; RF, random forest; UKB, UK Biobank; XGBoost, extreme gradient boosting

### Robustness and transferability

To assess robustness to missing data, we evaluated model performance across deciles defined by the proportion of missing variables in the internal validation set (**Fig. 2a**). Predictive performance remained relatively stable across deciles (AUROC range, 0.757–0.791). When stratified by data completeness, RAIC showed a larger advantage over the comparative models in participants with missing data (AUROC, 0.774 vs. 0.720–0.761) than in those with complete data (0.775 vs. 0.741–0.772; **Supplementary Table 5**). To further test robustness to missingness not seen during development, observed values were additionally masked at random; the performance of RAIC declined gradually, whereas that of XGBoost with native missing-value handling declined more steeply (AUROC at 80% masking, 0.698 vs. 0.601; **Supplementary Fig. 2**). Robust performance under a simulated feature-constrained setting was also observed using 13 parsimonious features in the KoGES (**Fig. 2b**). RAIC achieved an AUROC of 0.678 (95% CI, 0.615–0.741), which was not significantly different from that obtained with all available variables (0.702; 95% CI, 0.644–0.761; *P* = 0.098). The difference was likewise not significant in the RAIC-defined retained set (*P* = 0.530; **Supplementary Table 6**).

**Fig. 2.**
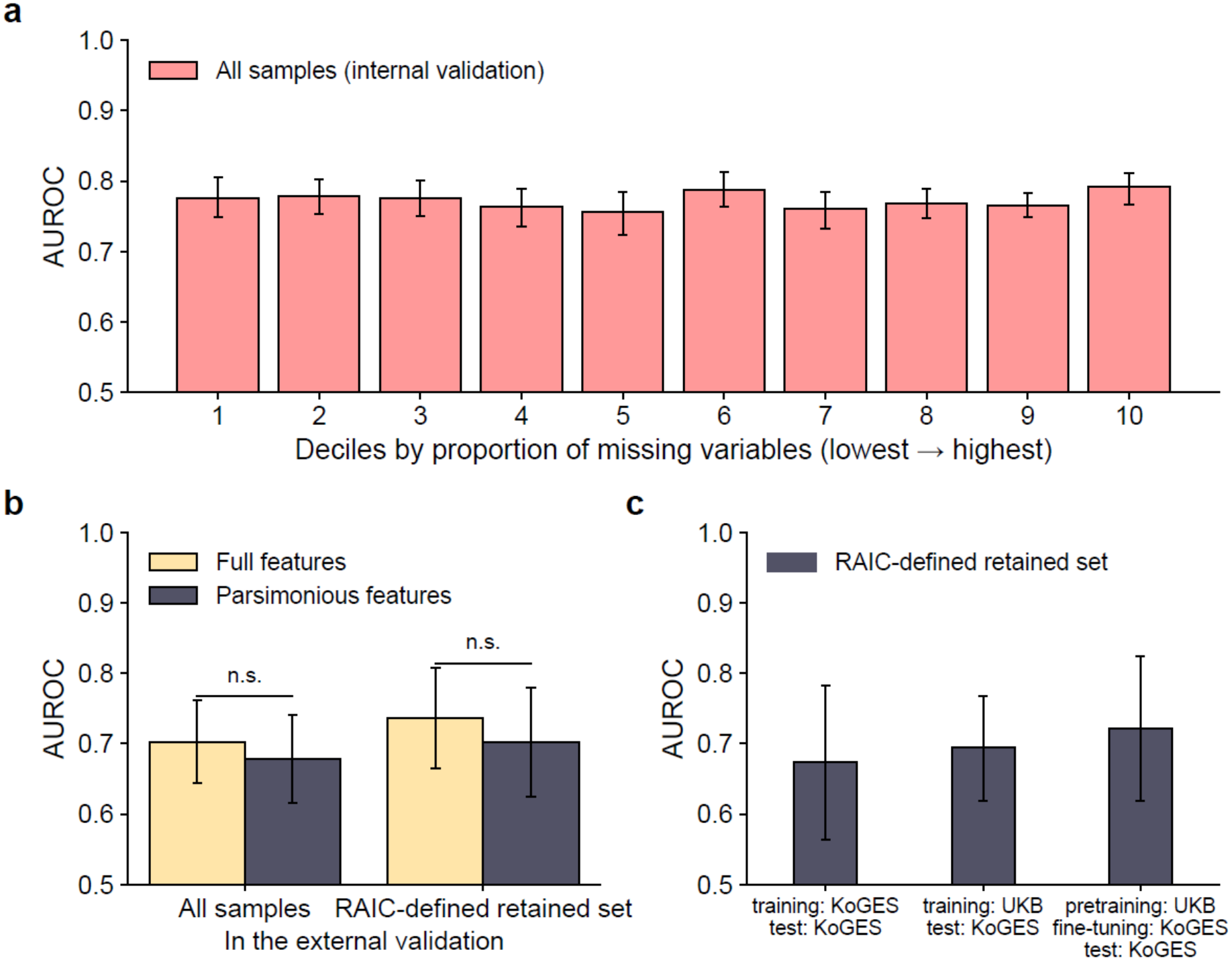
Robustness and transferability. (**a**) AUROCs across deciles defined by the proportion of missing variables. All samples of the internal validation were stratified into deciles according to the proportion of missing variables, and the AUROC was calculated within each decile. (**b**) Comparison of model performance with full features and under the condition of a simulated feature-constrained setting. RAIC was evaluated in the KoGES with the full set of features and with 13 predefined parsimonious features. (**c**) Comparison of model performance with mean AUROCs calculated across five-fold cross-validation in the KoGES cohort. Models were trained using three strategies: training on the KoGES only; training on the UKB only; and pretraining on the UKB followed by fine-tuning on the KoGES. Performance was evaluated on the RAIC-defined retained set using 13 parsimonious risk factors. Abbreviations: AUROC, area under receiver-operating characteristic curve; KoGES, Korean Genome and Epidemiology Study; n.s., not significant; RAIC, robust artificial intelligence framework to predict cardiovascular disease with incomplete data; UKB, UK Biobank

Transferability was evaluated in the RAIC-defined retained set of the KoGES using the parsimonious risk factors, with mean AUROCs across five test folds (**Fig. 2c** and **Supplementary Table 7**). Training only on the KoGES yielded the lowest AUROC (0.673; 95% CI, 0.563–0.783), followed by training only on the UKB (0.694; 95% CI, 0.619–0.768) and pretraining on the UKB with fine-tuning on the KoGES (0.721; 95% CI, 0.619–0.824). These findings suggest that RAIC can leverage large-scale cohort data when applied to a new cohort.

### Risk stratification

The predicted probability of the 5-year CVD incidence was defined as the risk score. Risk scores of the 5-year CVD incidence cases were significantly higher than those of the non-CVD cases (*P* < 0.001) (**Fig. 3a**). We examined whether the risk of CVD development over the course of the subsequent 5 years differed according to the predicted risk scores of individuals without incident CVD (**Fig. 3b**). Both the mean risk scores and observed 5-year to 10-year CVD incidence rates increased across risk score deciles. The observed 5-year to 10-year CVD incidence in the highest risk score decile was significantly higher than that in the lowest decile (incidence rate ratio, 38.28; 95% CI, 27.53–53.22).

**Fig. 3.**
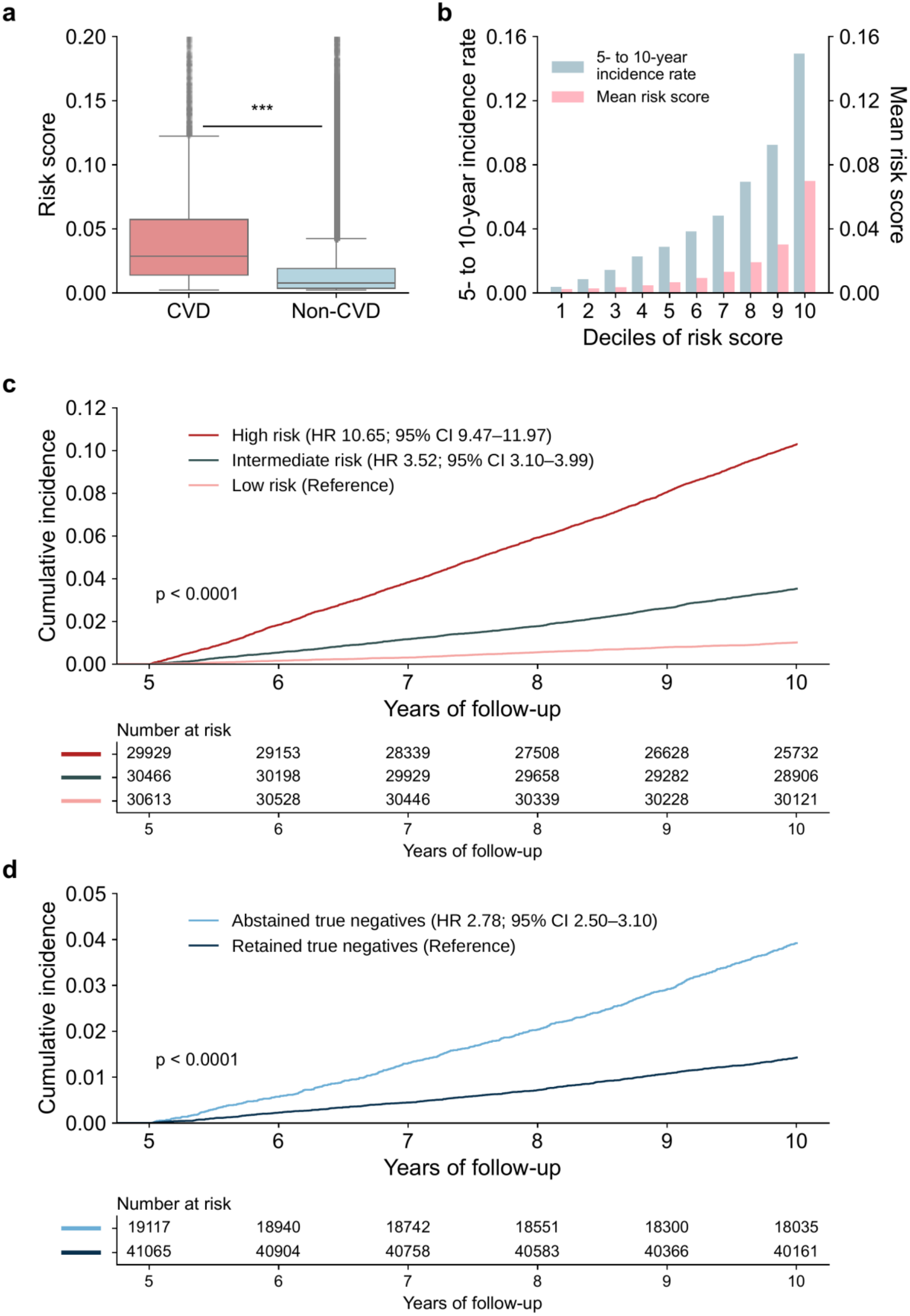
Risk stratification. (**a**) Distribution of risk scores of 5-year incident CVD and non-CVD cases. Asterisks (***) indicate statistically significant differences in distributions between groups. (**b**) Mean predicted risk score and 5-year to 10-year CVD incidence across risk score deciles among individuals without 5-year incident CVD. Light blue bars indicate CVD incidence rates during years 5 to 10. Light red bars represent mean predicted risk scores within each decile. (**c**) Survival analysis of the 10-year CVD incidence according to predicted risk score groups. Individuals without 5-year incident CVD who were alive at 5 years were stratified into low-risk (0%–33%; n = 30,613), intermediate-risk (33%–66%; n = 30,466), and high-risk (66%–100%; n = 29,929) groups based on predicted risk scores. The cumulative incidence of CVD differed significantly across groups (*P* < 0.0001). (**d**) Survival analysis of cases classified as true negatives by the RAIC model. Participants were stratified into retained and abstained groups that corresponded to low-uncertainty and high-uncertainty predictions, respectively. Survival curves were plotted with follow-up extended from 5 to 10 years. The abstained group exhibited a higher incidence of CVD than that of the retained group, and a statistically significant difference was observed between groups (*P* < 0.0001). In (**c**) and (**d**), cumulative incidence was estimated using the Kaplan–Meier method, with deaths from other causes treated as censored observations, and follow-up was censored at 10 years after each participant’s baseline assessment. Abbreviations: CVD, cardiovascular disease; RAIC, robust artificial intelligence framework to predict cardiovascular disease with incomplete data

We further stratified these individuals into high-risk (>66%; mean risk score, 0.037), intermediate-risk (33%–66%; mean risk score, 0.008), and low-risk (<33%; mean risk score, 0.003) groups according to the predicted risk (**Fig. 3c**). The high-risk group exhibited the highest cumulative incidence of CVD, followed by the intermediate-risk and low-risk groups (10.28%, 3.53%, and 1.02% at 10 years, respectively; *P* < 0.0001). Compared with the low-risk group, the hazard ratios for incident CVD were 3.52 (95% CI, 3.10–3.99) in the intermediate-risk group and 10.65 (95% CI, 9.47–11.97) in the high-risk group (both *P* < 0.0001). We also examined the relationship between RAIC-defined uncertainty and the subsequent 5-year CVD incidence among individuals classified as true negatives by RAIC. These individuals were stratified into the retained (n = 41,065; mean risk score, 0.004) and abstained (n = 19,117; mean risk score, 0.01) groups. The cumulative CVD incidence in the abstained group was higher than that in the retained group (3.92% vs. 1.43% at 10 years; hazard ratio, 2.78; 95% CI, 2.50–3.10; **Fig. 3d**).

### Explainability

We performed a SHapley Additive exPlanations (SHAP) analysis to quantify the contribution of each variable to the predicted CVD risk. Cardiometabolic risk factors, including age, sex, use of antiplatelets and antihypertensives, systolic blood pressure, and cystatin C, were among the largest contributors to the predicted risk (**Fig. 4a**). The contribution of age was non-linear, increasing more steeply after approximately 60 years of age (**Supplementary Fig. 3a**). The contribution of total cholesterol was more pronounced at higher apolipoprotein B levels (**Supplementary Fig. 3b**). A local SHAP analysis was performed for a randomly selected true-positive case from the RAIC-defined retained set (**Fig. 4b**). In this example, the predicted risk was increased mainly by older age (61.5 years), diastolic and systolic blood pressure (67.5 and 172.5 mmHg, respectively), a low high-density lipoprotein cholesterol level (1.01 mmol/L), and male sex, and to a lesser extent by apolipoprotein B (1.01 g/L) and urinary sodium (25.2 mmol/L). In contrast, a brisk usual walking pace, an excellent overall health rating, and a low cystatin C level (0.74 mg/L) were associated with a lower predicted risk.

**Fig. 4.**
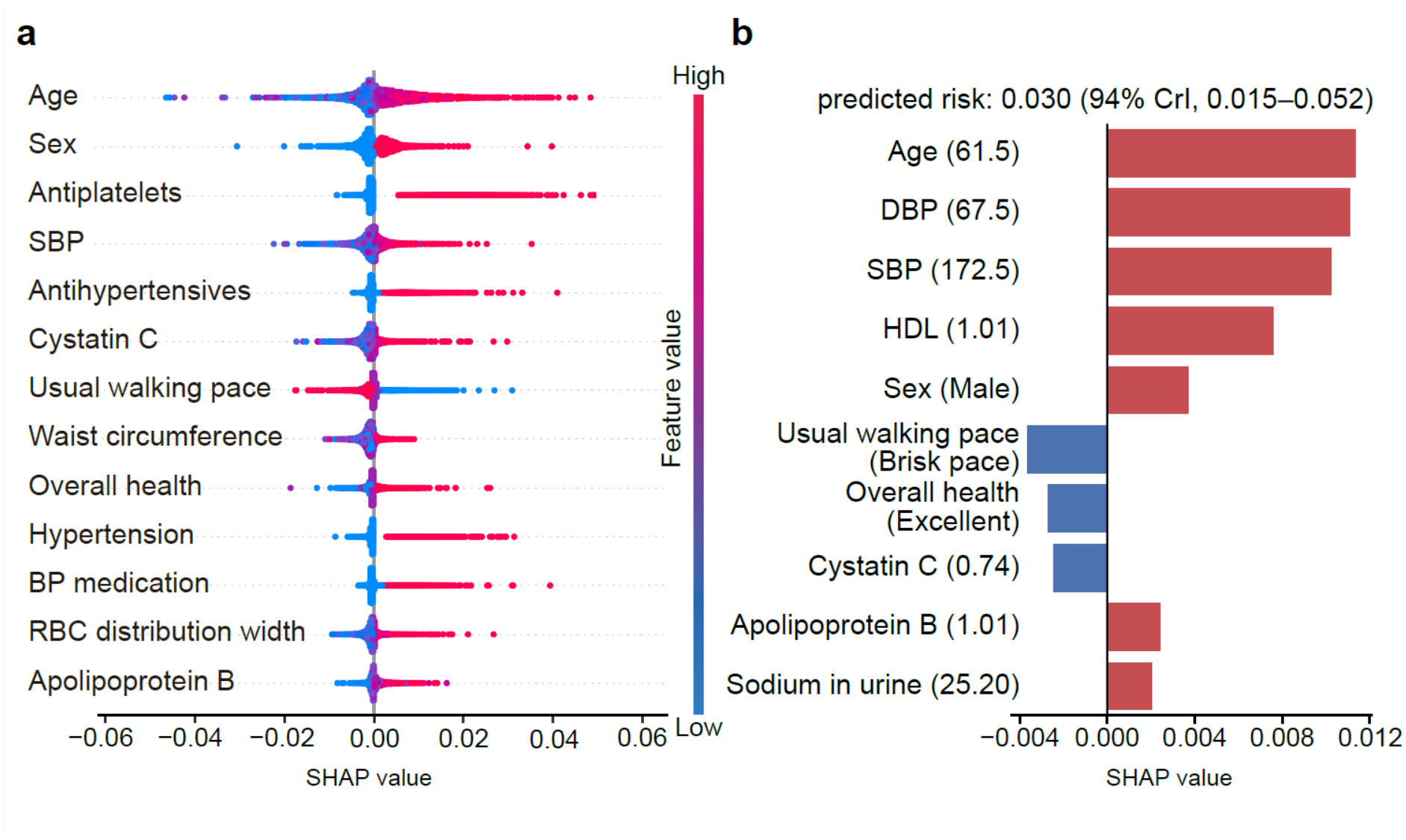
Explainability. (**a**) SHAP summary plot ranked by importance. For categorical variables, colors follow the coding in Supplementary Table 11: higher values (red) indicate male sex, medication use or a recorded diagnosis, a faster usual walking pace (1, slow; 2, steady average; 3, brisk), and a poorer overall health rating (1, excellent; 2, good; 3, fair; 4, poor). Hypertension denotes a recorded diagnosis in the circulatory disease category (ICD_CIRC; Supplementary Table 11). (**b**) Local SHAP of a randomly selected true-positive case from the RAIC-defined retained set showing the direction and magnitude of feature contributions to the model prediction. The predicted risk is shown with its 94% credible interval (CrI; 3rd–97th percentiles of 100 Monte Carlo dropout predictions). Feature values are indicated in parentheses (age, years; blood pressure, mmHg; HDL cholesterol, mmol/L; apolipoprotein B, g/L; cystatin C, mg/L; urinary sodium, mmol/L). Abbreviations: BP, blood pressure; CrI, credible interval; DBP, diastolic blood pressure; HDL, high-density lipoprotein; RBC, red blood cell; RAIC, robust artificial intelligence framework to predict cardiovascular disease with incomplete data; SBP, systolic blood pressure; SHAP, SHapley Additive exPlanations

## Discussion

In this study, we developed RAIC, which is a Transformer-based model used to predict incident CVD that outperformed existing risk prediction approaches in internal validation and performed comparably in external validation. RAIC maintained its performance despite incomplete data and was applied to an independent cohort from a different population without retraining. Collectively, these abilities suggest that RAIC has the potential to be deployed in low-resource clinical settings. Our model is publicly available (https://huggingface.co/thinkhong/RAIC) and can predict the personalized cardiovascular risk with interpretation via a Web platform (https://www.cvdrisk.io/).

Advanced computational models have been increasingly applied to cardiovascular risk prediction, and several algorithms have been provided as tools to help clinicians measure the risk by medical associations.^4–6^ In particular, machine learning and deep learning models can learn complex interactions from large datasets. RAIC models cross-feature interactions through a feature-level self-attention architecture while directly encoding missing values, and its advantage over the comparative models was greater among participants with missing data than among those with complete data (**Supplementary Table 5**). Uncertainty-based abstention identified participants for whom predictions were more reliable, and explicit disclosure of credible intervals may prevent blind faith in the model’s prediction in clinical decision-making. Classical imputation methods assume stable feature distributions and missingness mechanisms between development and testing.^9–11^ Therefore, classifier performance could be sensitive to the test-time missingness rate, and poorly matched imputations can distort data distributions. In contrast, RAIC has the ability to predict the outcome of an incomplete case without additional imputation. RAIC avoids the conventional liabilities by directly encoding the missing state. Our model can interpret predictions based on only the available variables without distortion by imputation, and it can induce abstention through uncertainty. This imputation-free approach may reduce disparities in low-resource clinical settings with scarce available diagnostics. RAIC can also predict risk using a parsimonious set of routinely available variables, including basic physical measurements, blood cell counts, and creatinine, making it potentially suitable for primary care settings with limited resources. Unlike previous studies that evaluated model performance in complete cases,^8^ we assessed RAIC in the KoGES using a limited set of variables and including participants with incomplete data. Further evaluation of the application of our model in resource-limited settings such as LMICs is required.

Blood pressure-related variables and biomarkers associated with CVD, such as cystatin C and apolipoprotein B, were among the most influential features in the SHAP analysis. Body mass index was not a top-ranked variable; however, waist circumference was a top-ranked variable, thus matching recent research trends^15^ (**Fig. 4a**). The high importance of antiplatelet use may partly reflect coronary disease at baseline that was not used to exclude participants, such as stable angina. A sensitivity analysis excluding antiplatelet users and participants with such conditions yielded similar results (**Supplementary Table 8**).

Despite these promising results, our study had several limitations. To assess the applicability of our model in LMICs, we simulated a data-limited environment by restricting the feature set of the KoGES rather than using real-world data from LMICs. Although this simulation provided a proxy for resource-constrained settings, it may not have fully captured the complexity and heterogeneity of LMIC populations and healthcare infrastructures. The outcome definitions also differed between the cohorts; in the KoGES, CVD was based on self-reported physician diagnoses over approximately 6 years and did not include atrial fibrillation or peripheral vascular disease. The absolute risks predicted by RAIC were not well calibrated and required recalibration. In the reduced-feature setting, fine-tuning on the KoGES improved performance over the UKB-trained model only in the RAIC-defined retained set, and the improvement was not statistically significant. Future studies should leverage larger and more diverse training datasets and assess the applicability of the model using real-world cohorts from LMICs.

## Methods

### Dataset and variables

This study included individuals from the UKB and KoGES prospective population-based cohorts (**Supplementary Fig. 4**). The UKB was used for model development and internal validation, whereas the KoGES was used for independent external validation. The UKB comprises more than 500,000 participants 40 to 69 years of age recruited across the United Kingdom between 2006 and 2010. The KoGES Ansan and Ansung study is a community-based cohort of Korean adults.^16^ We used data from 5,493 participants provided by the National Biobank of Korea and excluded those who did not attend the follow-up examination, had CVD at baseline, or had missing CVD information, leaving 4,553 participants for external validation. A total of 145 candidate variables considered relevant to CVD were extracted from the UKB and categorized into the following groups: physical measurements (n = 7); blood biomarkers (n = 48); urine biomarkers (n = 3); alcohol consumption (n = 3); smoking habits (n = 5); dietary intake (n = 12); sleep patterns (n = 7); physical activity (n = 11); self-reported medical conditions (n = 16); morbidity (n = 10); and medication use (n = 23). For external validation, we selected 24 variables available in both the UKB and KoGES. To evaluate model performance under a simulated feature-constrained setting, we further chose a parsimonious subset of 13 variables. Variable selection was based on previous studies of diagnostic availability in LMICs.^7^ The selected variables included age, sex, systolic blood pressure, diastolic blood pressure, waist circumference, white blood cell count, red blood cell count, hemoglobin, hematocrit, platelet count, creatinine, total bilirubin, and antihypertensive medication use.

The UKB cohort (n = 475,781) was randomly divided into training (80%) and test (20%) sets, and 20% of the training set was allocated to model optimization (tuning set). External validation was performed using the full KoGES dataset (n = 4,553). Transferability was evaluated by five-fold cross-validation in the KoGES using identical test folds.

### Outcome definition

The primary outcome was the 5-year CVD incidence. In the UKB, CVD was defined as a composite of coronary artery disease (myocardial infarction, coronary revascularization, or coronary death), peripheral vascular disease, ischemic stroke, and atrial fibrillation identified using hospital inpatient records (International Classification of Diseases 9^th^ revision, International Classification of Diseases 10^th^ revision, and Office of Population Censuses and Surveys Classification of Interventions and Procedures codes), death registry records (primary and secondary causes of death; UK Biobank data fields 40001 and 40002), and self-reported medical conditions and operations (UK Biobank data fields 20002 and 20004) (**Supplementary Table 9**). The earliest recorded date across all sources was used as the date of CVD diagnosis, and participants whose CVD diagnosis date preceded the baseline assessment were excluded as having prevalent CVD (n = 26,628), leaving 475,781 of 502,409 participants. Follow-up was continued until the first CVD event, death, or December 31, 2021, which allowed at least 5 years of potential follow-up for all participants. Participants who died without CVD within 5 years were classified as not having incident CVD. For analyses of CVD incidence up to 10 years (**Fig. 3b–d**), follow-up was censored at 10 years after each participant’s baseline assessment. In the KoGES, CVD was defined as a composite of self-reported physician-diagnosed myocardial infarction, coronary artery disease, and stroke of any type. Participants with CVD at baseline were excluded. Incident CVD was defined as CVD newly reported at the follow-up examination approximately 6 years after baseline (**Supplementary Table 10**).

### Model development

We developed an FT-Transformer-based risk prediction model.^17^ FT-Transformer is a Transformer architecture designed for tabular data that uses separate embedding schemes for continuous and categorical variables. Continuous variables are embedded through an element-wise product between the input value and a trainable variable-specific embedding vector, followed by the addition of a learnable bias term. Categorical variables are embedded using standard lookup-based embeddings, followed by the addition of a learnable bias term. The resulting variable embeddings are concatenated, and a classification (CLS) token is prepended to the input sequence. The CLS token is randomly initialized and refined through self-attention across transformer layers to capture global sample-level information. The model input comprised 69 continuous and 76 categorical variables, which, together with the CLS token and a separator (SEP) token, formed an input sequence padded to a maximum length of 256; padding tokens were excluded from attention using an attention mask. The embedding dimension was set to 128 for both continuous and categorical variables. The transformer backbone was adapted from the DistilBERT architecture^18^ with a lightweight configuration for tabular input, consisting of eight layers with 16 attention heads per layer and a feed-forward dimension of 1,024 with GELU activation. The final CLS representation was passed through a classification head with ReLU activation to generate a scalar risk score.

Missing values were encoded using the masking token ([MASK]), the same token used to mask values during pretraining, so that the handling of masked inputs learned during pretraining carried over directly to missing data. No samples were excluded because of missingness. Pretraining used a masked token prediction objective, in which 15% of tokens were masked at random and, in addition, missingness patterns observed in other participants were applied to 15% of participants (copy-masking). The model was then fine-tuned on binary case/control labels using the binary cross-entropy loss. AdamW was used as the optimizer, and the batch size was set to 1,024. Dropout was applied at a rate of 0.1 to the embeddings, feed-forward layers, and attention weights and at a rate of 0.2 to the classification head. Models were implemented in PyTorch and Hugging Face Transformers (version 4.41) and trained on NVIDIA A100 GPUs.

### Comparative models

We compared RAIC with logistic regression, random forest, XGBoost, the Cox proportional hazards model, and the FRS.^19^ Logistic regression and random forest were implemented using scikit-learn, XGBoost using the xgboost library, and the Cox proportional hazards model using the survival package in R; the FRS was calculated according to the published algorithm. Hyperparameters were optimized using the same training and tuning sets as RAIC. For these models, missing values were imputed using multivariate imputation by chained equations^20^ with random forests in the miceRanger R package^21^ (one imputed dataset, five iterations, and 30 trees). As a comparator that handles missing values without imputation, we also trained XGBoost with its built-in handling of missing values (XGBoost with native missing-value handling); elsewhere, XGBoost refers to the model trained on imputed data.

For external validation, the comparative models were retrained in the UKB with only the 24 variables available in both cohorts and then applied to the imputed KoGES data. RAIC was applied directly without retraining, with unavailable variables encoded using the masking token.

RAIC was additionally compared with three guideline-recommended clinical risk scores: the pooled cohort equations (PCE),^4^ the American Heart Association Predicting Risk of cardiovascular disease EVENTs (PREVENT) equations,^6^ and the Systematic COronary Risk Evaluation 2 (SCORE2).^5^ These scores were calculated from the same imputed data, with current smoking defined as smoking on most or all days or occasionally and diabetes defined as an HbA1c level of ≥48 mmol/mol or, in the UKB, the use of antidiabetic medication, insulin, or metformin. The PCE for White individuals were applied to all participants except those of Black ethnicity. PREVENT was calculated using the base equation for 10-year total CVD risk, with the estimated glomerular filtration rate derived from serum creatinine using the 2021 Chronic Kidney Disease Epidemiology Collaboration equation,^22^ and could not be calculated in the KoGES because statin use was not available. SCORE2 was calculated using the low-risk region coefficients, with SCORE2-OP for participants aged ≥70 years^23^ and diabetes entered as a binary predictor. Discrimination was compared for the 5-year outcome and, because these scores were developed to predict 10-year risk, also for 10-year incident CVD in the UKB.

### Calculating uncertainty

Predictive uncertainty was estimated using Monte Carlo dropout.^13^ For each test sample, 100 forward passes were performed with all dropout layers active, and the mean of the resulting predicted probabilities was used as the predicted risk. A sample was classified as uncertain if the decision threshold, determined using the Youden index in the tuning set, lay between the 3rd and 97th percentiles of its predicted probabilities; the remaining samples formed the RAIC-defined retained set. All models were evaluated in both the full test set and the RAIC-defined retained set. To examine whether the gain in the retained set reflected only the exclusion of borderline predictions, logistic regression, XGBoost, and the Cox proportional hazards model were also evaluated in equal-sized sets retained by their own distance from the decision threshold, and their AUROCs were compared with those in the RAIC-defined retained set using paired bootstrap resampling.

### Model interpretation

Model interpretability was assessed using SHAP analysis.^24^ SHAP values for the predicted CVD probability were estimated using the permutation explainer with 10 permutations in 1,000 randomly selected participants from the test set. Because RAIC encodes missing values with a masking token, a single record with all variables masked was used as the background, so that SHAP values represent the contribution of each observed variable relative to a record with no observed variables. Global feature importance was quantified as the mean absolute SHAP value, and local SHAP values were used to explain individual predictions. Non-linearity of the age contribution was tested by comparing linear and natural cubic spline fits using an F test, and the breakpoint was estimated using segmented linear regression with a 95% CI from 1,000 bootstrap samples. Effect modification of the total cholesterol contribution by apolipoprotein B was tested with an F test using SHAP values on the log-odds scale. To examine whether this pattern was also present in the observed data, we separately fitted a logistic regression model for 5-year incident CVD in the UKB that included total cholesterol, apolipoprotein B, their interaction, age, and sex.

### Statistical analysis

Baseline characteristics were compared between cohorts using appropriate tests for continuous and categorical variables. Discrimination was assessed using the AUROC with 95% CIs calculated by the DeLong method, and the AUPRC and sensitivity at 90% specificity were reported as additional measures. Differences between RAIC and each comparative model were assessed using two-sided paired DeLong tests for the AUROC and paired bootstrap resampling for the other measures. In the UKB internal validation set, performance was also compared between participants with complete data and those with at least one missing variable. To assess robustness to missingness not seen during development, a fixed proportion (10%–80%, in steps of 10%) of each participant’s observed values in the UKB test set was additionally set to missing completely at random, and values that were already missing were left unchanged.

Masking was repeated three times at each proportion, and the same masks were applied to both models without retraining: RAIC received the masked values as masking tokens, and XGBoost with native missing-value handling treated them as missing. AUROCs were averaged across the three replicates, and the two models were compared using paired DeLong tests in each replicate, with the largest of the three *P* values reported.

Calibration was assessed using the observed-to-expected (O/E) ratio, calibration intercept and slope, and calibration plots. Predicted risks were recalibrated by logistic recalibration of the model’s logit, fitted in the UKB tuning set for the UKB and with 10-fold cross-validation in the KoGES. Risk scores were compared between groups using Student’s t test. Cumulative CVD incidence was estimated using the Kaplan–Meier method, with deaths from other causes treated as censored observations, and compared using the log-rank test. Hazard ratios were estimated using Cox proportional hazards models, with the low-risk group as the reference across risk groups and the retained group as the reference for the comparison between abstained and retained true negatives.

## Data Availability

UK Biobank data used in this study were obtained under approved application number 33002. The data are available to bona fide researchers through the UK Biobank access management system upon institutional and ethical approval. We obtained the KoGES cohort from the National Biobank of Korea, the Korea Disease Control and Prevention Agency, Republic of Korea (NBK-2022-063). Detailed information regarding KoGES data access and distribution is available via the Korea Biobank Project website.

https://www.ukbiobank.ac.uk/enable-your-research/apply-for-access

https://www.kdca.go.kr/contents.es?mid=a30326000000

## Acknowledgments

This research has been conducted using the UK Biobank Resource under application number 33002. This study was conducted with bioresources from the National Biobank of Korea, the Korea Disease Control and Prevention Agency, Republic of Korea (NBK-2022-063). We thank all participants of the UK Biobank and the Korean Genome and Epidemiology Study. This study was supported by the National Research Foundation of Korea (NRF) [grant number RS-2023-00262527]. This work was supported by the new faculty research fund of Ajou University School of Medicine. This research was also supported by the Basic Science Research Program through the NRF funded by the Ministry of Education [grant number RS-2023-00245412] and the Ministry of Science and ICT (MSIT) [grant number RS-2026-25488937]. We would like to thank Editage (www.editage.co.kr) for English language editing.

## Author contributions

Y.C.L. conceived the study. Y.C.L., S.H., and H.-H.W. designed the study. H.-H.W. provided the datasets used in this study. S.H. and Y.C.L. preprocessed the data. I.S. defined the coronary artery disease phenotype. S.H. and Y.C.L. developed, trained, and evaluated the model. S.H., I.-S.H., and H.K. performed the statistical analyses and model evaluation. A.K. contributed to the model concept. Y.C.L., S.H., and H.-H.W. interpreted the results. S.H. and Y.C.L. wrote the manuscript under the supervision of H.-H.W. All authors critically revised and approved the final manuscript. S.H. and Y.C.L. contributed equally to this work.

## Ethics declarations

The UKB study received ethical approval from the National Research Ethics Committee (REC reference 11/NW/0382). All research procedures were performed in accordance with the principles of the Declaration of Helsinki. All participants in the UKB provided written informed consent.

## Data availability

UK Biobank data used in this study were obtained under approved application number 33002. The data are available to bona fide researchers through the UK Biobank access management system (https://www.ukbiobank.ac.uk/enable-your-research/apply-for-access) upon institutional and ethical approval. We obtained the KoGES cohort from the National Biobank of Korea, the Korea Disease Control and Prevention Agency, Republic of Korea (NBK-2022-063). Detailed information regarding KoGES data access and distribution is available via the Korea Biobank Project website (https://www.kdca.go.kr/contents.es?mid=a30326000000).

## Code availability

The trained RAIC model is publicly available at https://huggingface.co/thinkhong/RAIC, and a web-based risk calculator is available at https://www.cvdrisk.io/. The implementation of the proposed model was developed based on the DistilBERT implementation provided by the Hugging Face Transformers library and the original FT-Transformer implementation. The Hugging Face DistilBERT implementation is available at https://huggingface.co/docs/transformers/model_doc/distilbert. The original FT-Transformer implementation is available at https://github.com/yandex-research/rtdl-revisiting-models.

