## Supplementary_information for "Artificial intelligence for cardiovascular risk assessments with incomplete data: prospective cohort study and external validation"

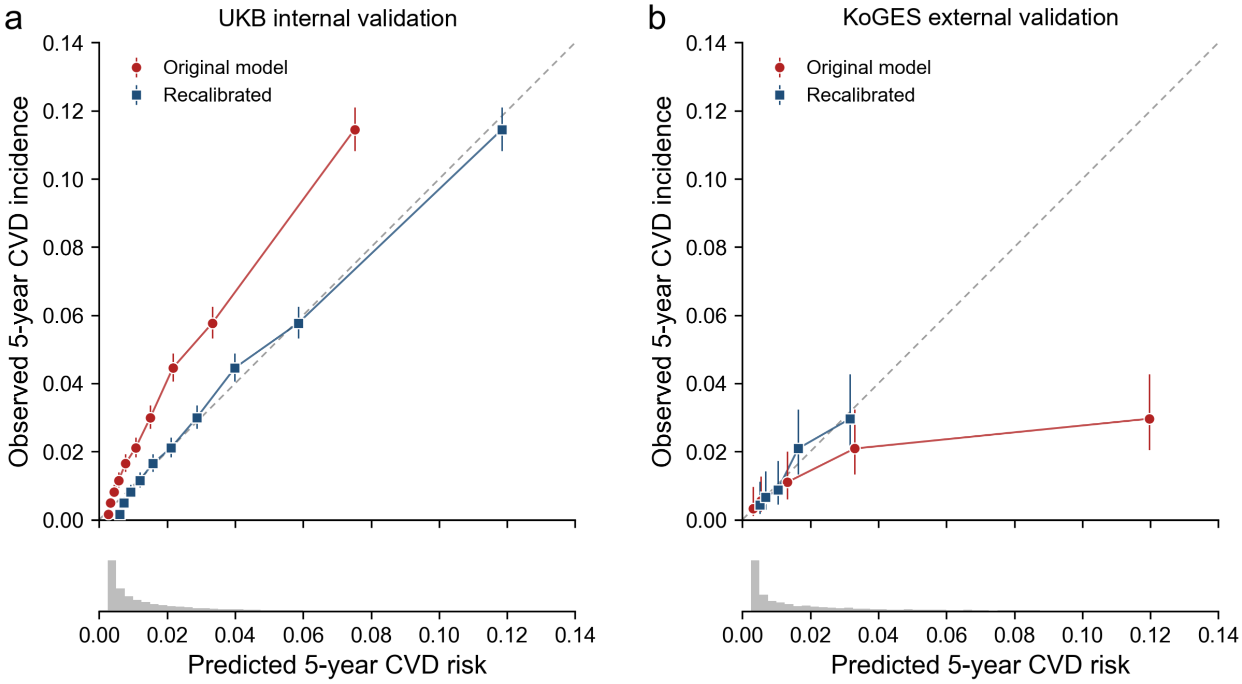


**Supplementary Fig. 1. Calibration of RAIC for 5-year CVD risk before and after recalibration.** (**a**) UKB internal validation set (n = 95,156; 2,957 events). Recalibration was fitted in the UKB tuning set (n = 76,125). The observed-to-expected (O/E) ratio, calibration intercept, and calibration slope were 1.73, 0.59, and 0.93 before recalibration and 0.98, −0.02, and 1.02 afterward. (**b**) KoGES external validation cohort (n = 4,553; 64 events), with a follow-up examination approximately 6 years after baseline. Recalibration was performed using 10-fold cross-validation. The corresponding values were 0.40, −0.99, and 0.50 before recalibration and 1.00, 0.00, and 0.96 afterward. Points represent observed 5-year CVD incidence versus mean predicted risk across deciles of predicted risk in the UKB and quintiles in the KoGES. Error bars indicate 95% Wilson confidence intervals, and the dashed line indicates perfect calibration. Recalibration was performed using logistic recalibration of the model logit. The ideal values are 0 for the calibration intercept (calibration-in-the-large) and 1 for the calibration slope. Gray strips below each panel show the distribution of predicted risks from the original model. Predictions above 0.14 are not shown (UKB, n = 619; KoGES, n = 242). Abbreviations: CVD, cardiovascular disease; KoGES, Korean Genome and Epidemiology Study; O/E, observed-to-expected; RAIC, robust artificial intelligence framework to predict cardiovascular disease with incomplete data; UKB, UK Biobank

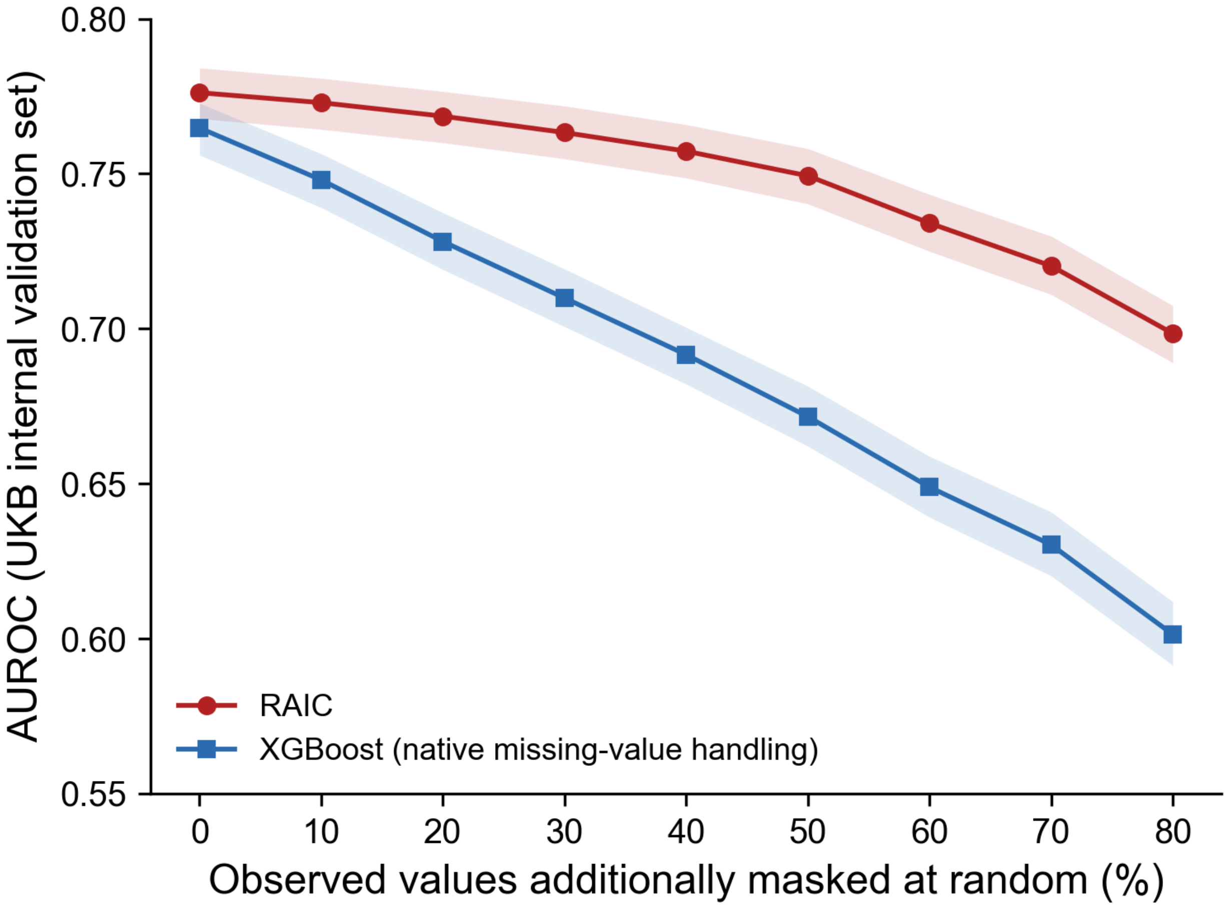


**Supplementary Fig. 2. Discrimination of RAIC and XGBoost with native missing-value handling under additional random missingness.** In the UKB internal validation set (n = 95,156; 2,957 incident CVD events within 5 years), 10%–80% of each participant’s observed predictor values were additionally set to missing completely at random, and both models were evaluated on the same masked data without retraining. Points show the mean AUROC across three masking replicates at each proportion (0%, no additional masking), and shaded bands show bootstrap 95% CIs averaged across replicates. The AUROC difference between RAIC and XGBoost increased from 0.011 at 0% to 0.097 at 80% ($P < 0.001$ at all proportions; paired DeLong test). Abbreviations: AUROC, area under the receiver-operating characteristic curve; CI, confidence interval; CVD, cardiovascular disease; RAIC, robust artificial intelligence framework to predict cardiovascular disease with incomplete data; UKB, UK Biobank; XGBoost, extreme gradient boosting

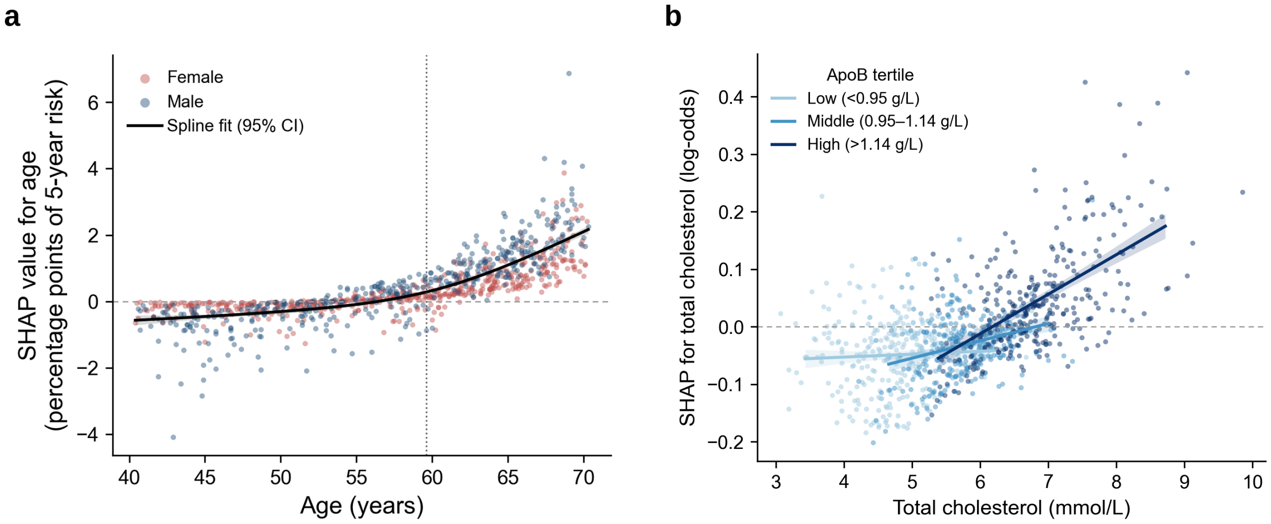


**Supplementary Fig. 3. SHAP dependence plots for age and total cholesterol.** SHAP values were estimated in 1,000 randomly selected participants from the UKB internal validation set. (**a**) SHAP values for age, expressed as percentage points of predicted 5-year CVD risk and colored by sex. The black line represents a natural cubic spline fit with its 95% CI ($P < 0.001$ vs. linear fit), and the dotted line indicates the estimated breakpoint at 59.6 years (95% CI, 58.6–60.3). (**b**) SHAP values for total cholesterol on the log-odds scale among participants with measurements of both total cholesterol and ApoB (n = 934), colored by ApoB tertile. Lines represent linear fits with 95% CIs. The association between total cholesterol and its SHAP value became stronger with increasing ApoB tertile, with slopes of 0.005, 0.032, and 0.074 log-odds per SD ($P < 0.001$ for effect modification). Consistent with this pattern, a logistic regression model for incident CVD in the UKB showed a positive interaction between total cholesterol and ApoB (age- and sex-adjusted OR per SD × SD, 1.066; 95% CI, 1.053–1.080). Abbreviations: ApoB, apolipoprotein B; CI, confidence interval; CVD, cardiovascular disease; OR, odds ratio; SD, standard deviation; SHAP, SHapley Additive exPlanations; UKB, UK Biobank

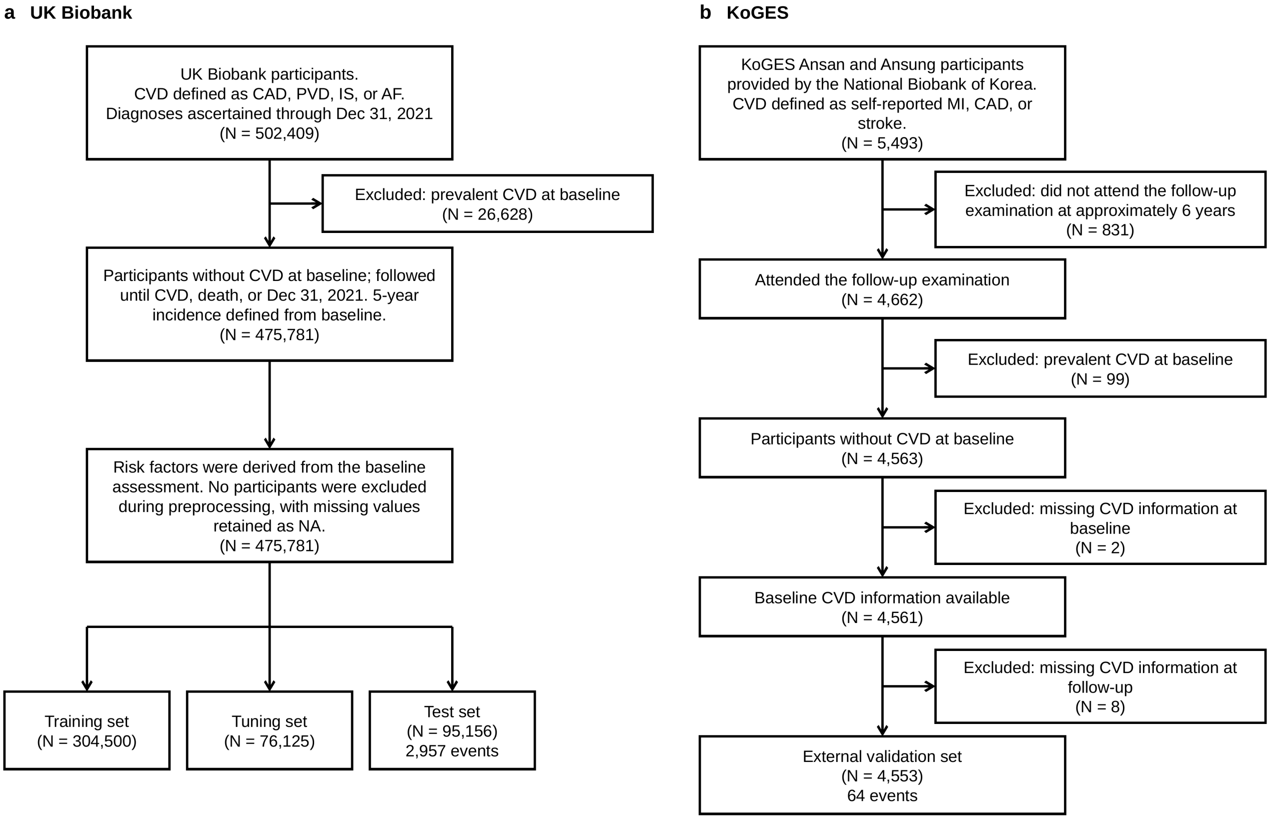


**Supplementary Fig. 4. Flow of participants in the UKB and KoGES.** (**a**) UKB participants used for model development and internal validation. Participants with CVD before baseline were excluded, but no participants were excluded because of missing data. The remaining participants were randomly divided into training, tuning, and test sets, and the test set was used for internal validation. (**b**) KoGES participants used for external validation, with exclusions applied sequentially. Events indicate incident CVD within 5 years in the UKB and CVD reported at the follow-up examination approximately 6 years after baseline in the KoGES. Abbreviations: AF, atrial fibrillation; CAD, coronary artery disease; CVD, cardiovascular disease; IS, ischemic stroke; KoGES, Korean Genome and Epidemiology Study; MI, myocardial infarction; NA, not available; PVD, peripheral vascular disease; UKB, UK Biobank

**Supplementary Table 1.** Distribution of all variables in the UKB and KoGES

| INDEX | Variable | Description | Level / Statistic | UKB (n=475,781) | KoGES (n=4,553) | P-value (UKB vs KoGES) |
|---|---|---|---|---|---|---|
| 1 | AGE_Continuous | Age | mean (SD) | 56.75 (8.08) | 51.43 (8.44) | <0.001 |
| | | | Missing, n (%) | 0 (0.0%) | 0 (0.0%) | |
| 2 | SEX_Categorical | Sex | 0: female | 266,325 (56.0%) | 2,397 (52.6%) | <0.001 |
| | | | 1: male | 209,456 (44.0%) | 2,156 (47.4%) | |
| | | | Missing, n (%) | 0 (0.0%) | 0 (0.0%) | |
| 3 | SBP_Continuous | Systolic blood pressure | mean (SD) | 137.72 (18.49) | 120.79 (18.02) | <0.001 |
| | | | Missing, n (%) | 28,795 (6.1%) | 7 (0.2%) | |
| 4 | DBP_Continuous | Diastolic blood pressure | mean (SD) | 82.35 (10.11) | 80.08 (11.25) | <0.001 |
| | | | Missing, n (%) | 28,379 (6.0%) | 7 (0.2%) | |
| 5 | f.48.0.0_Continuous | Waist circumference | mean (SD) | 89.85 (13.26) | 82.56 (8.59) | <0.001 |
| | | | Missing, n (%) | 2,312 (0.5%) | 5 (0.1%) | |
| 6 | f.30620.0.0_Continuous | Alanine aminotransferase | mean (SD) | 22.72 (11.04) | 24.69 (30.09) | <0.001 |
| | | | Missing, n (%) | 34,602 (7.3%) | 3 (0.1%) | |
| 7 | f.30650.0.0_Continuous | Aspartate aminotransferase | mean (SD) | 25.60 (7.18) | 25.61 (18.76) | 0.967 |
| | | | Missing, n (%) | 35,523 (7.5%) | 0 (0.0%) | |
| 8 | f.30690.0.0_Continuous | Cholesterol | mean (SD) | 5.74 (1.12) | 5.15 (0.92) | <0.001 |
| | | | Missing, n (%) | 31,264 (6.6%) | 0 (0.0%) | |
| 9 | f.30700.0.0_Continuous | Creatinine | mean (SD) | 71.46 (14.23) | 72.76 (18.22) | <0.001 |
| | | | Missing, n (%) | 32,076 (6.7%) | 0 (0.0%) | |
| 10 | f.30710.0.0_Continuous | C-reactive protein | mean (SD) | 2.25 (2.74) | 2.22 (5.36) | 0.743 |
| | | | Missing, n (%) | 36,815 (7.7%) | 0 (0.0%) | |
| 11 | f.30730.0.0_Continuous | Gamma glutamyltransferase | mean (SD) | 34.11 (26.12) | 34.15 (48.60) | 0.954 |
| | | | Missing, n (%) | 35,105 (7.4%) | 0 (0.0%) | |
| 12 | f.30750.0.0_Continuous | HbA1c | mean (SD) | 35.52 (4.82) | 39.61 (10.09) | <0.001 |
| | | | Missing, n (%) | 38,432 (8.1%) | 0 (0.0%) | |
| 13 | f.30760.0.0_Continuous | HDL cholesterol | mean (SD) | 1.46 (0.37) | 1.28 (0.30) | <0.001 |
| | | | Missing, n (%) | 69,358 (14.6%) | 0 (0.0%) | |
| 14 | f.30840.0.0_Continuous | Total bilirubin | mean (SD) | 8.86 (3.68) | 10.47 (5.58) | <0.001 |
| | | | Missing, n (%) | 37,020 (7.8%) | 0 (0.0%) | |
| 15 | f.30870.0.0_Continuous | Triglycerides | mean (SD) | 1.70 (0.92) | 1.73 (1.25) | 0.153 |
| | | | Missing, n (%) | 34,503 (7.3%) | 0 (0.0%) | |
| 16 | f.30000.0.0_Continuous | White blood cell (leukocyte) count | mean (SD) | 6.83 (1.73) | 6.49 (1.76) | <0.001 |
| | | | Missing, n (%) | 23,661 (5.0%) | 0 (0.0%) | |
| 17 | f.30010.0.0_Continuous | Red blood cell (erythrocyte) count | mean (SD) | 4.51 (0.41) | 4.43 (0.47) | <0.001 |
| | | | Missing, n (%) | 23,566 (5.0%) | 0 (0.0%) | |
| 18 | f.30020.0.0_Continuous | Haemoglobin concentration | mean (SD) | 14.17 (1.23) | 13.58 (1.59) | <0.001 |
| | | | Missing, n (%) | 23,491 (4.9%) | 0 (0.0%) | |
| 19 | f.30030.0.0_Continuous | Haematocrit percentage | mean (SD) | 41.05 (3.49) | 41.02 (4.56) | 0.649 |
| | | | Missing, n (%) | 23,428 (4.9%) | 0 (0.0%) | |
| 20 | f.30080.0.0_Continuous | Platelet count | mean (SD) | 253.16 (57.41) | 266.02 (62.89) | <0.001 |
| | | | Missing, n (%) | 24,055 (5.1%) | 0 (0.0%) | |
| 21 | f.30510.0.0_Continuous | Creatinine (enzymatic) in urine | mean (SD) | 8722.53 (5539.59) | 9514.82 (5271.69) | <0.001 |
| | | | Missing, n (%) | 18,585 (3.9%) | 2,508 (55.1%) | |
| 22 | f.1239.0.0_Categorical | Current tobacco smoking | 0: no | 424,911 (89.5%) | 3,505 (77.0%) | <0.001 |
| | | | 1: yes on most or all days | 36,683 (7.7%) | 1,048 (23.0%) | |
| | | | 2: only occasionally | 12,963 (2.7%) | 0 (0.0%) | |
| | | | Missing, n (%) | 1,224 (0.3%) | 0 (0.0%) | |

| INDEX | Variable | Description | Level / Statistic | UKB (n=475,781) | KoGES (n=4,553) | P-value (UKB vs KoGES) |
|---|---|---|---|---|---|---|
| 23 | f.1249.0.0_Categorical | Past tobacco smoking | 1: smoked on most or all days | 110,107 (25.2%) | 0 (0.0%) | <0.001 |
| | | | 2: smoked occasionally | 62,375 (14.3%) | 732 (16.1%) | |
| | | | 3: just tried once or twice | 70,629 (16.2%) | 0 (0.0%) | |
| | | | 4: I have never smoked | 193,341 (44.3%) | 3,821 (83.9%) | |
| | | | Missing, n (%) | 39,329 (8.3%) | 0 (0.0%) | |
| 24 | MED_ANTIHYP_Categorical | Self-reported regular prescription medication interviewed by a trained nurse: antihypertensive drugs | 1: yes | 92,598 (19.5%) | 477 (10.5%) | <0.001 |
| | | | 0: no | 383,183 (80.5%) | 4,076 (89.5%) | |
| | | | Missing, n (%) | 0 (0.0%) | 0 (0.0%) | |
| 25 | RACE_Categorical | Ethnic background | 1: white | 447,350 (94.5%) | N/A | |
| | | | 2: mixed | 2,842 (0.6%) | N/A | |
| | | | 3: asian | 9,226 (1.9%) | N/A | |
| | | | 4: black | 7,841 (1.7%) | N/A | |
| | | | 5: Chinese | 1,542 (0.3%) | N/A | |
| | | | 6: others | 4,379 (0.9%) | N/A | |
| | | | Missing, n (%) | 2,601 (0.5%) | N/A | |
| 26 | f.21001.0.0_Continuous | BMI | mean (SD) | 27.27 (4.59) | N/A | |
| | | | Missing, n (%) | 4,312 (0.9%) | N/A | |
| 27 | f.30610.0.0_Continuous | Alkaline phosphatase | mean (SD) | 82.84 (22.59) | N/A | |
| | | | Missing, n (%) | 32,498 (6.8%) | N/A | |
| 28 | f.30640.0.0_Continuous | Apolipoprotein B | mean (SD) | 1.04 (0.24) | N/A | |
| | | | Missing, n (%) | 33,282 (7.0%) | N/A | |
| 29 | f.30670.0.0_Continuous | Urea | mean (SD) | 5.35 (1.27) | N/A | |
| | | | Missing, n (%) | 32,450 (6.8%) | N/A | |
| 30 | f.30720.0.0_Continuous | Cystatin C | mean (SD) | 0.90 (0.14) | N/A | |
| | | | Missing, n (%) | 32,611 (6.9%) | N/A | |
| 31 | f.30740.0.0_Continuous | Fasting blood glucose | mean (SD) | 5.02 (0.76) | N/A | |
| | | | Missing, n (%) | 73,087 (15.4%) | N/A | |
| 32 | f.30770.0.0_Continuous | IGF-1 | mean (SD) | 21.41 (5.53) | N/A | |
| | | | Missing, n (%) | 34,058 (7.2%) | N/A | |
| 33 | f.30780.0.0_Continuous | LDL direct | mean (SD) | 3.59 (0.85) | N/A | |
| | | | Missing, n (%) | 32,079 (6.7%) | N/A | |
| 34 | f.30880.0.0_Continuous | Urate | mean (SD) | 306.69 (78.98) | N/A | |
| | | | Missing, n (%) | 31,770 (6.7%) | N/A | |
| 35 | f.30040.0.0_Continuous | Mean corpuscular volume | mean (SD) | 91.15 (4.27) | N/A | |
| | | | Missing, n (%) | 25,268 (5.3%) | N/A | |
| 36 | f.30050.0.0_Continuous | Mean corpuscular haemoglobin | mean (SD) | 31.46 (1.67) | N/A | |
| | | | Missing, n (%) | 25,651 (5.4%) | N/A | |
| 37 | f.30060.0.0_Continuous | Mean corpuscular haemoglobin concentration | mean (SD) | 34.50 (0.93) | N/A | |
| | | | Missing, n (%) | 23,773 (5.0%) | N/A | |
| 38 | f.30070.0.0_Continuous | Red blood cell (erythrocyte) distribution width | mean (SD) | 13.43 (0.80) | N/A | |
| | | | Missing, n (%) | 26,531 (5.6%) | N/A | |
| 39 | f.30090.0.0_Continuous | Platelet crit | mean (SD) | 0.23 (0.05) | N/A | |
| | | | Missing, n (%) | 24,085 (5.1%) | N/A | |
| 40 | f.30100.0.0_Continuous | Mean platelet (thrombocyte) volume | mean (SD) | 9.32 (1.06) | N/A | |
| | | | Missing, n (%) | 23,798 (5.0%) | N/A | |
| 41 | f.30110.0.0_Continuous | Platelet distribution width | mean (SD) | 16.48 (0.51) | N/A | |
| | | | Missing, n (%) | 24,097 (5.1%) | N/A | |
| 42 | f.30120.0.0_Continuous | Lymphocyte count | mean (SD) | 1.94 (0.61) | N/A | |
| | | | Missing, n (%) | 24,299 (5.1%) | N/A | |

| INDEX | Variable | Description | Level / Statistic | UKB (n=475,781) | KoGES (n=4,553) | P-value (UKB vs KoGES) |
|---|---|---|---|---|---|---|
| 43 | f.30130.0.0_Continuous | Monocyte count | mean (SD) | 0.47 (0.16) | N/A | |
| | | | Missing, n (%) | 24,506 (5.2%) | N/A | |
| 44 | f.30140.0.0_Continuous | Neutrophill count | mean (SD) | 4.18 (1.34) | N/A | |
| | | | Missing, n (%) | 25,351 (5.3%) | N/A | |
| 45 | f.30150.0.0_Continuous | Eosinophill count | mean (SD) | 0.17 (0.11) | N/A | |
| | | | Missing, n (%) | 26,531 (5.6%) | N/A | |
| 46 | f.30160.0.0_Continuous | Basophill count | mean (SD) | 0.03 (0.04) | N/A | |
| | | | Missing, n (%) | 26,012 (5.5%) | N/A | |
| 47 | f.30170.0.0_Continuous | Nucleated red blood cell count | mean (SD) | 0.00 (0.01) | N/A | |
| | | | Missing, n (%) | 26,512 (5.6%) | N/A | |
| 48 | f.30180.0.0_Continuous | Lymphocyte percentage | mean (SD) | 28.95 (7.27) | N/A | |
| | | | Missing, n (%) | 24,606 (5.2%) | N/A | |
| 49 | f.30190.0.0_Continuous | Monocyte percentage | mean (SD) | 6.97 (2.12) | N/A | |
| | | | Missing, n (%) | 25,050 (5.3%) | N/A | |
| 50 | f.30200.0.0_Continuous | Neutrophill percentage | mean (SD) | 60.91 (8.22) | N/A | |
| | | | Missing, n (%) | 24,840 (5.2%) | N/A | |
| 51 | f.30210.0.0_Continuous | Eosinophill percentage | mean (SD) | 2.50 (1.61) | N/A | |
| | | | Missing, n (%) | 26,663 (5.6%) | N/A | |
| 52 | f.30220.0.0_Continuous | Basophill percentage | mean (SD) | 0.54 (0.38) | N/A | |
| | | | Missing, n (%) | 26,302 (5.5%) | N/A | |
| 53 | f.30240.0.0_Continuous | Reticulocyte percentage | mean (SD) | 1.32 (0.51) | N/A | |
| | | | Missing, n (%) | 31,671 (6.7%) | N/A | |
| 54 | f.30250.0.0_Continuous | Reticulocyte count | mean (SD) | 0.06 (0.02) | N/A | |
| | | | Missing, n (%) | 31,637 (6.6%) | N/A | |
| 55 | f.30260.0.0_Continuous | Mean reticulocyte volume | mean (SD) | 105.84 (7.47) | N/A | |
| | | | Missing, n (%) | 32,267 (6.8%) | N/A | |
| 56 | f.30270.0.0_Continuous | Mean sphered cell volume | mean (SD) | 82.83 (5.17) | N/A | |
| | | | Missing, n (%) | 31,666 (6.7%) | N/A | |
| 57 | f.30280.0.0_Continuous | Immature reticulocyte fraction | mean (SD) | 0.29 (0.06) | N/A | |
| | | | Missing, n (%) | 31,592 (6.6%) | N/A | |
| 58 | f.30290.0.0_Continuous | High light scatter reticulocyte percentage | mean (SD) | 0.39 (0.20) | N/A | |
| | | | Missing, n (%) | 31,239 (6.6%) | N/A | |
| 59 | f.30300.0.0_Continuous | High light scatter reticulocyte count | mean (SD) | 0.02 (0.01) | N/A | |
| | | | Missing, n (%) | 31,796 (6.7%) | N/A | |
| 60 | f.30520.0.0_Continuous | Potassium in urine | mean (SD) | 62.89 (33.79) | N/A | |
| | | | Missing, n (%) | 18,104 (3.8%) | N/A | |
| 61 | f.30530.0.0_Continuous | Sodium in urine | mean (SD) | 77.23 (44.03) | N/A | |
| | | | Missing, n (%) | 18,485 (3.9%) | N/A | |
| 62 | f.1558.0.0_Categorical | Alcohol intake frequency. | 1: daily or almost daily | 96,017 (20.2%) | N/A | |
| | | | 2: three or four times a week | 109,928 (23.2%) | N/A | |
| | | | 3: once or twice a week | 123,000 (25.9%) | N/A | |
| | | | 4: one to three times a month | 53,198 (11.2%) | N/A | |
| | | | 5: special occasions only | 54,723 (11.5%) | N/A | |
| | | | 6: never | 37,523 (7.9%) | N/A | |
| | | | Missing, n (%) | 1,392 (0.3%) | N/A | |
| 63 | f.1628.0.0_Categorical | Alcohol intake versus 10 years previously | 1: more nowadays | 73,023 (16.8%) | N/A | |
| | | | 2: about the same | 165,389 (38.1%) | N/A | |
| | | | 3: less nowadays | 195,127 (45.0%) | N/A | |
| | | | Missing, n (%) | 42,242 (8.9%) | N/A | |

| INDEX | Variable | Description | Level / Statistic | UKB (n=475,781) | KoGES (n=4,553) | P-value (UKB vs KoGES) |
| --- | --- | --- | --- | --- | --- | --- |
| 64 | f.20117.0.0_Categorical | Alcohol drinker status | 0: never | 21,006 (4.4%) | N/A | |
| | | | 1: previous | 16,373 (3.5%) | N/A | |
| | | | 2: current | 436,866 (92.1%) | N/A | |
| | | | Missing, n (%) | 1,536 (0.3%) | N/A | |
| 65 | f.1259.0.0_Categorical | Smoking/smokers in household | 0: no | 390,110 (89.8%) | N/A | |
| | | | 1: yes one household member smokes | 38,982 (9.0%) | N/A | |
| | | | 2: yes more than one household member smokes | 5,088 (1.2%) | N/A | |
| | | | Missing, n (%) | 41,601 (8.7%) | N/A | |
| 66 | f.1269.0.0_Integer | Exposure to tobacco smoke at home | mean (SD) | 0.16 (1.08) | N/A | |
| | | | Missing, n (%) | 51,779 (10.9%) | N/A | |
| 67 | f.1279.0.0_Integer | Exposure to tobacco smoke outside home | mean (SD) | 0.35 (1.06) | N/A | |
| | | | Missing, n (%) | 77,914 (16.4%) | N/A | |
| 68 | f.1299.0.0_Integer | Salad / raw vegetable intake | mean (SD) | 2.20 (1.75) | N/A | |
| | | | Missing, n (%) | 31,719 (6.7%) | N/A | |
| 69 | f.1329.0.0_Categorical | Oily fish intake | 0: never | 52,199 (11.1%) | N/A | |
| | | | 1: less than once a week | 157,685 (33.4%) | N/A | |
| | | | 2: once a week | 178,435 (37.8%) | N/A | |
| | | | 3: 2-4 times a week | 79,244 (16.8%) | N/A | |
| | | | 4: 5-6 times a week | 3,310 (0.7%) | N/A | |
| | | | 5: once or more daily | 1,103 (0.2%) | N/A | |
| | | | Missing, n (%) | 3,805 (0.8%) | N/A | |
| 70 | f.1349.0.0_Categorical | Processed meat intake | 0: never | 44,886 (9.5%) | N/A | |
| | | | 1: less than once a week | 145,221 (30.7%) | N/A | |
| | | | 2: once a week | 138,090 (29.2%) | N/A | |
| | | | 3: 2-4 times a week | 126,995 (26.8%) | N/A | |
| | | | 4: 5-6 times a week | 14,691 (3.1%) | N/A | |
| | | | 5: once or more daily | 3,822 (0.8%) | N/A | |
| | | | Missing, n (%) | 2,076 (0.4%) | N/A | |
| 71 | f.1359.0.0_Categorical | Poultry intake | 0: never | 24,711 (5.2%) | N/A | |
| | | | 1: less than once a week | 50,813 (10.7%) | N/A | |
| | | | 2: once a week | 169,769 (35.8%) | N/A | |
| | | | 3: 2-4 times a week | 217,755 (46.0%) | N/A | |
| | | | 4: 5-6 times a week | 9,421 (2.0%) | N/A | |
| | | | 5: once or more daily | 1,387 (0.3%) | N/A | |
| | | | Missing, n (%) | 1,925 (0.4%) | N/A | |
| 72 | f.1369.0.0_Categorical | Beef intake | 0: never | 53,176 (11.2%) | N/A | |
| | | | 1: less than once a week | 215,404 (45.6%) | N/A | |
| | | | 2: once a week | 149,717 (31.7%) | N/A | |
| | | | 3: 2-4 times a week | 53,181 (11.3%) | N/A | |
| | | | 4: 5-6 times a week | 848 (0.2%) | N/A | |
| | | | 5: once or more daily | 370 (0.1%) | N/A | |
| | | | Missing, n (%) | 3,085 (0.6%) | N/A | |
| 73 | f.1379.0.0_Categorical | Lamb/mutton intake | 0: never | 84,178 (17.8%) | N/A | |
| | | | 1: less than once a week | 267,535 (56.7%) | N/A | |
| | | | 2: once a week | 105,584 (22.4%) | N/A | |
| | | | 3: 2-4 times a week | 13,809 (2.9%) | N/A | |
| | | | 4: 5-6 times a week | 306 (0.1%) | N/A | |
| | | | 5: once or more daily | 223 (0.0%) | N/A | |
| | | | Missing, n (%) | 4,146 (0.9%) | N/A | |

| INDEX | Variable | Description | Level / Statistic | UKB (n=475,781) | KoGES (n=4,553) | P-value (UKB vs KoGES) |
|---|---|---|---|---|---|---|
| 74 | f.1389.0.0_Categorical | Pork intake | 0: never | 82,184 (17.4%) | N/A | |
| | | | 1: less than once a week | 268,413 (56.9%) | N/A | |
| | | | 2: once a week | 104,505 (22.1%) | N/A | |
| | | | 3: 2-4 times a week | 16,044 (3.4%) | N/A | |
| | | | 4: 5-6 times a week | 443 (0.1%) | N/A | |
| | | | 5: once or more daily | 232 (0.0%) | N/A | |
| | | | Missing, n (%) | 3,960 (0.8%) | N/A | |
| 75 | f.1408.0.0_Categorical | Cheese intake | 1: Less than once a week | 79,391 (17.2%) | N/A | |
| | | | 2: Once a week | 98,866 (21.4%) | N/A | |
| | | | 3: 2-4 times a week | 209,816 (45.4%) | N/A | |
| | | | 4: 5-6 times a week | 44,742 (9.7%) | N/A | |
| | | | 5: Once or more daily | 17,179 (3.7%) | N/A | |
| | | | 0: Never | 12,443 (2.7%) | N/A | |
| | | | Missing, n (%) | 13,344 (2.8%) | N/A | |
| 76 | f.1478.0.0_Categorical | Salt added to food | 1: never/rarely | 263,144 (55.4%) | N/A | |
| | | | 2: sometimes | 133,494 (28.1%) | N/A | |
| | | | 3: usually | 55,172 (11.6%) | N/A | |
| | | | 4: always | 22,927 (4.8%) | N/A | |
| | | | Missing, n (%) | 1,044 (0.2%) | N/A | |
| 77 | f.1488.0.0_Integer | Tea intake | mean (SD) | 3.44 (2.58) | N/A | |
| | | | Missing, n (%) | 18,459 (3.9%) | N/A | |
| 78 | f.1528.0.0_Integer | Water intake | mean (SD) | 2.85 (2.09) | N/A | |
| | | | Missing, n (%) | 37,931 (8.0%) | N/A | |
| 79 | f.1538.0.0_Categorical | Major dietary changes in the last 5 years | 0: no | 291,623 (61.6%) | N/A | |
| | | | 1: yes because of illness | 45,084 (9.5%) | N/A | |
| | | | 2: yes because of other reasons | 136,840 (28.9%) | N/A | |
| | | | Missing, n (%) | 2,234 (0.5%) | N/A | |
| 80 | f.1160.0.0_Integer | Sleep duration | mean (SD) | 7.14 (1.05) | N/A | |
| | | | Missing, n (%) | 5,349 (1.1%) | N/A | |
| 81 | f.1170.0.0_Categorical | Getting up in morning | 1: not at all easy | 18,511 (3.9%) | N/A | |
| | | | 2: not very easy | 66,601 (14.2%) | N/A | |
| | | | 3: fairly easy | 234,815 (49.9%) | N/A | |
| | | | 4: very easy | 150,526 (32.0%) | N/A | |
| | | | Missing, n (%) | 5,328 (1.1%) | N/A | |
| 82 | f.1180.0.0_Categorical | Morning/evening person (chronotype) | 1: definitely a 'morning' person | 113,655 (27.0%) | N/A | |
| | | | 2: more a 'morning' than 'evening' person | 149,517 (35.5%) | N/A | |
| | | | 3: more an 'evening' than a 'morning' person | 119,936 (28.5%) | N/A | |
| | | | 4: definitely an 'evening' person | 37,903 (9.0%) | N/A | |
| | | | Missing, n (%) | 54,770 (11.5%) | N/A | |
| 83 | f.1190.0.0_Categorical | Nap during day | 1: never/rarely | 270,593 (57.1%) | N/A | |
| | | | 2: sometimes | 179,714 (37.9%) | N/A | |
| | | | 3: usually | 23,700 (5.0%) | N/A | |
| | | | Missing, n (%) | 1,774 (0.4%) | N/A | |
| 84 | f.1200.0.0_Categorical | Sleeplessness / insomnia | 1: never/rarely | 115,199 (24.3%) | N/A | |
| | | | 2: sometimes | 227,072 (47.9%) | N/A | |
| | | | 3: usually | 132,106 (27.8%) | N/A | |
| | | | Missing, n (%) | 1,404 (0.3%) | N/A | |
| 85 | f.1210.0.0_Categorical | Snoring | 1: yes | 162,942 (37.0%) | N/A | |
| | | | 2: no | 277,812 (63.0%) | N/A | |
| | | | Missing, n (%) | 35,027 (7.4%) | N/A | |

| INDEX | Variable | Description | Level / Statistic | UKB (n=475,781) | KoGES (n=4,553) | P-value (UKB vs KoGES) |
|---|---|---|---|---|---|---|
| 86 | f.1220.0.0_Categorical | Daytime dozing / sleeping | 0: never/rarely | 361,256 (76.5%) | N/A | |
| | | | 1: sometimes | 98,401 (20.8%) | N/A | |
| | | | 2: often | 12,636 (2.7%) | N/A | |
| | | | 3: all of the time | 40 (0.0%) | N/A | |
| | | | Missing, n (%) | 3,448 (0.7%) | N/A | |
| 87 | f.864.0.0_Integer | Number of days/week walked 10+ minutes | mean (SD) | 5.39 (1.93) | N/A | |
| | | | Missing, n (%) | 9,363 (2.0%) | N/A | |
| 88 | f.874.0.0_Integer | Duration of walks | mean (SD) | 56.23 (60.29) | N/A | |
| | | | Missing, n (%) | 77,088 (16.2%) | N/A | |
| 89 | f.884.0.0_Integer | Number of days/week of moderate physical activity 10+ minutes | mean (SD) | 3.63 (2.33) | N/A | |
| | | | Missing, n (%) | 25,285 (5.3%) | N/A | |
| 90 | f.904.0.0_Integer | Number of days/week of vigorous physical activity 10+ minutes | mean (SD) | 1.85 (1.96) | N/A | |
| | | | Missing, n (%) | 25,490 (5.4%) | N/A | |
| 91 | f.924.0.0_Categorical | Usual walking pace | 1: slow | 34,676 (7.4%) | N/A | |
| | | | 2: steady average | 249,035 (52.8%) | N/A | |
| | | | 3: brisk | 188,004 (39.9%) | N/A | |
| | | | Missing, n (%) | 4,066 (0.9%) | N/A | |
| 92 | f.943.0.0_Categorical | Frequency of stair climbing in last 4 weeks | 0: none | 41,154 (8.8%) | N/A | |
| | | | 1: 1-5 times a day | 94,277 (20.2%) | N/A | |
| | | | 2: 6-10 times a day | 170,130 (36.4%) | N/A | |
| | | | 3: 11-15 times a day | 87,474 (18.7%) | N/A | |
| | | | 4: 16-20 times a day | 40,691 (8.7%) | N/A | |
| | | | 5: more than 20 times a day | 33,328 (7.1%) | N/A | |
| | | | Missing, n (%) | 8,727 (1.8%) | N/A | |
| 93 | f.6164.0_1_Categorical | Types of physical activity in last 4 weeks: walking for pleasure (not as a means of transport) | 1: yes | 334,267 (70.3%) | N/A | |
| | | | 0: no | 141,514 (29.7%) | N/A | |
| | | | Missing, n (%) | 0 (0.0%) | N/A | |
| 94 | f.6164.0_2_Categorical | Types of physical activity in last 4 weeks: other exercises (eg: swimming, cycling, keep fit, bowling) | 1: yes | 226,158 (47.5%) | N/A | |
| | | | 0: no | 249,623 (52.5%) | N/A | |
| | | | Missing, n (%) | 0 (0.0%) | N/A | |
| 95 | f.6164.0_3_Categorical | Types of physical activity in last 4 weeks: strenuous sports | 1: yes | 48,725 (10.2%) | N/A | |
| | | | 0: no | 427,056 (89.8%) | N/A | |
| | | | Missing, n (%) | 0 (0.0%) | N/A | |
| 96 | f.6164.0_4_Categorical | Types of physical activity in last 4 weeks: light DIY (eg: pruning, watering the lawn) | 1: yes | 236,776 (49.8%) | N/A | |
| | | | 0: no | 239,005 (50.2%) | N/A | |
| | | | Missing, n (%) | 0 (0.0%) | N/A | |
| 97 | f.6164.0_5_Categorical | Types of physical activity in last 4 weeks: heavy DIY (eg: weeding, lawn mowing, carpentry, digging) | 1: yes | 195,066 (41.0%) | N/A | |
| | | | 0: no | 280,715 (59.0%) | N/A | |
| | | | Missing, n (%) | 0 (0.0%) | N/A | |

| INDEX | Variable | Description | Level / Statistic | UKB (n=475,781) | KoGES (n=4,553) | P-value (UKB vs KoGES) |
|---|---|---|---|---|---|---|
| 98 | f.134.0.0_Categorical | Number of self-reported cancers | 0 | 435,891 (91.8%) | N/A | |
| | | | 1 | 36,497 (7.7%) | N/A | |
| | | | 2 | 2,328 (0.5%) | N/A | |
| | | | 3 | 212 (0.0%) | N/A | |
| | | | 4 | 28 (0.0%) | N/A | |
| | | | 5 | 6 (0.0%) | N/A | |
| | | | 6 | 2 (0.0%) | N/A | |
| | | | Missing, n (%) | 817 (0.2%) | N/A | |
| 99 | f.135.0.0_Integer | Number of self-reported non-cancer illnesses | mean (SD) | 1.72 (1.68) | N/A | |
| | | | Missing, n (%) | 2,486 (0.5%) | N/A | |
| 100 | f.136.0.0_Integer | Number of operations, self-reported | mean (SD) | 1.66 (1.45) | N/A | |
| | | | Missing, n (%) | 3,116 (0.7%) | N/A | |
| 101 | f.137.0.0_Integer | Number of treatments/medications taken | mean (SD) | 2.22 (2.37) | N/A | |
| | | | Missing, n (%) | 2,258 (0.5%) | N/A | |
| 102 | f.2178.0.0_Categorical | Overall health rating | 1: excellent | 80,646 (17.1%) | N/A | |
| | | | 2: good | 278,393 (58.9%) | N/A | |
| | | | 3: fair | 95,129 (20.1%) | N/A | |
| | | | 4: poor | 18,442 (3.9%) | N/A | |
| | | | Missing, n (%) | 3,171 (0.7%) | N/A | |
| 103 | f.2188.0.0_Categorical | Long-standing illness, disability or infirmity | 1: yes | 140,969 (30.4%) | N/A | |
| | | | 0: no | 322,271 (69.6%) | N/A | |
| | | | Missing, n (%) | 12,541 (2.6%) | N/A | |
| 104 | f.2306.0.0_Categorical | Weight change compared with 1 year ago | 0: no - weigh about the same | 261,792 (56.2%) | N/A | |
| | | | 2: yes - gained weight | 133,234 (28.6%) | N/A | |
| | | | 3: yes - lost weight | 71,057 (15.2%) | N/A | |
| | | | Missing, n (%) | 9,698 (2.0%) | N/A | |
| 105 | f.2463.0.0_Categorical | Fractured/broken bones in last 5 years | 0: never | 427,339 (90.5%) | N/A | |
| | | | 1: previous | 44,865 (9.5%) | N/A | |
| | | | 2: current | 0 (0.0%) | N/A | |
| | | | Missing, n (%) | 3,577 (0.8%) | N/A | |
| 106 | f.6159.0_1_Categorical | Pain type(s) experienced in last month: headache | 1: yes | 98,675 (20.7%) | N/A | |
| | | | 0: no | 377,106 (79.3%) | N/A | |
| | | | Missing, n (%) | 0 (0.0%) | N/A | |
| 107 | f.6159.0_2_Categorical | Pain type(s) experienced in last month: facial pain | 1: yes | 8,796 (1.8%) | N/A | |
| | | | 0: no | 466,985 (98.2%) | N/A | |
| | | | Missing, n (%) | 0 (0.0%) | N/A | |
| 108 | f.6159.0_3_Categorical | Pain type(s) experienced in last month: neck or shoulder pain | 1: yes | 109,601 (23.0%) | N/A | |
| | | | 0: no | 366,180 (77.0%) | N/A | |
| | | | Missing, n (%) | 0 (0.0%) | N/A | |
| 109 | f.6159.0_4_Categorical | Pain type(s) experienced in last month: back pain | 1: yes | 121,660 (25.6%) | N/A | |
| | | | 0: no | 354,121 (74.4%) | N/A | |
| | | | Missing, n (%) | 0 (0.0%) | N/A | |
| 110 | f.6159.0_5_Categorical | Pain type(s) experienced in last month: stomach or abdominal pain | 1: yes | 41,347 (8.7%) | N/A | |
| | | | 0: no | 434,434 (91.3%) | N/A | |
| | | | Missing, n (%) | 0 (0.0%) | N/A | |

| INDEX | Variable | Description | Level / Statistic | UKB (n=475,781) | KoGES (n=4,553) | P-value (UKB vs KoGES) |
| --- | --- | --- | --- | --- | --- | --- |
| 111 | f.6159.0_6_Categorical | Pain type(s) experienced in last month: hip pain | 1: yes | 51,858 (10.9%) | N/A | |
| | | | 0: no | 423,923 (89.1%) | N/A | |
| | | | Missing, n (%) | 0 (0.0%) | N/A | |
| 112 | f.6159.0_7_Categorical | Pain type(s) experienced in last month: knee pain | 1: yes | 101,147 (21.3%) | N/A | |
| | | | 0: no | 374,634 (78.7%) | N/A | |
| | | | Missing, n (%) | 0 (0.0%) | N/A | |
| 113 | f.6159.0_8_Categorical | Pain type(s) experienced in last month: pain all over the body | 1: yes | 7,922 (1.7%) | N/A | |
| | | | 0: no | 467,859 (98.3%) | N/A | |
| | | | Missing, n (%) | 0 (0.0%) | N/A | |
| 114 | ICD_BLD_Categorical | Diagnoses: blood disorders | 1: yes | 3,213 (0.7%) | N/A | |
| | | | 0: no | 472,568 (99.3%) | N/A | |
| | | | Missing, n (%) | 0 (0.0%) | N/A | |
| 115 | ICD_CANCER_Categorical | Diagnoses: cancer | 1: yes | 22,486 (4.7%) | N/A | |
| | | | 0: no | 453,295 (95.3%) | N/A | |
| | | | Missing, n (%) | 0 (0.0%) | N/A | |
| 116 | ICD_MET_Categorical | Diagnoses: metabolic disorders | 1: yes | 14,182 (3.0%) | N/A | |
| | | | 0: no | 461,599 (97.0%) | N/A | |
| | | | Missing, n (%) | 0 (0.0%) | N/A | |
| 117 | ICD_MENTAL_Categorical | Diagnoses: mental disorders | 1: yes | 5,112 (1.1%) | N/A | |
| | | | 0: no | 470,669 (98.9%) | N/A | |
| | | | Missing, n (%) | 0 (0.0%) | N/A | |
| 118 | ICD_NEURO_Categorical | Diagnoses: neurologic disorders | 1: yes | 2,523 (0.5%) | N/A | |
| | | | 0: no | 473,258 (99.5%) | N/A | |
| | | | Missing, n (%) | 0 (0.0%) | N/A | |
| 119 | ICD_RESP_Categorical | Diagnoses: respiratory diseases | 1: yes | 17,588 (3.7%) | N/A | |
| | | | 0: no | 458,193 (96.3%) | N/A | |
| | | | Missing, n (%) | 0 (0.0%) | N/A | |
| 120 | ICD_GASTRO_Categorical | Diagnoses: gastrointestinal diseases | 1: yes | 37,490 (7.9%) | N/A | |
| | | | 0: no | 438,291 (92.1%) | N/A | |
| | | | Missing, n (%) | 0 (0.0%) | N/A | |
| 121 | ICD_CIRC_Categorical | Diagnoses: circulatory diseases | 1: yes | 28,994 (6.1%) | N/A | |
| | | | 0: no | 446,787 (93.9%) | N/A | |
| | | | Missing, n (%) | 0 (0.0%) | N/A | |
| 122 | ICD_RENAL_Categorical | Diagnoses: renal diseases | 1: yes | 1,148 (0.2%) | N/A | |
| | | | 0: no | 474,633 (99.8%) | N/A | |
| | | | Missing, n (%) | 0 (0.0%) | N/A | |
| 123 | ICD_AIM_Categorical | Diagnoses: autoimmune diseases | 1: yes | 12,711 (2.7%) | N/A | |
| | | | 0: no | 463,070 (97.3%) | N/A | |
| | | | Missing, n (%) | 0 (0.0%) | N/A | |
| 124 | f.6155.0_Categorical | Vitamin and mineral supplements | 1: yes | 71,793 (15.1%) | N/A | |
| | | | 0: no | 403,988 (84.9%) | N/A | |
| | | | Missing, n (%) | 0 (0.0%) | N/A | |
| 125 | f.6177.0_1_Categorical | Medication for cholesterol, blood pressure or diabetes: cholesterol lowering medication | 1: yes | 37,200 (7.8%) | N/A | |
| | | | 0: no | 438,581 (92.2%) | N/A | |
| | | | Missing, n (%) | 0 (0.0%) | N/A | |

| INDEX | Variable | Description | Level / Statistic | UKB (n=475,781) | KoGES (n=4,553) | P-value (UKB vs KoGES) |
| --- | --- | --- | --- | --- | --- | --- |
| 126 | f.6177.0_2_Categorical | Medication for cholesterol, blood pressure or diabetes: blood pressure medication | 1: yes | 43,125 (9.1%) | N/A | |
| | | | 0: no | 432,656 (90.9%) | N/A | |
| | | | Missing, n (%) | 0 (0.0%) | N/A | |
| 127 | f.6177.0_3_Categorical | Medication for cholesterol, blood pressure or diabetes: insulin | 1: yes | 2,541 (0.5%) | N/A | |
| | | | 0: no | 473,240 (99.5%) | N/A | |
| | | | Missing, n (%) | 0 (0.0%) | N/A | |
| 128 | f.6154.0_Categorical | Medication for pain relief, constipation, heartburn | 1: yes | 199,650 (42.0%) | N/A | |
| | | | 0: no | 276,131 (58.0%) | N/A | |
| | | | Missing, n (%) | 0 (0.0%) | N/A | |
| 129 | f.6153.0_1_Categorical | Medication for cholesterol, blood pressure, diabetes, or take exogenous hormones: cholesterol lowering medication | 1: yes | 30,455 (6.4%) | N/A | |
| | | | 0: no | 445,326 (93.6%) | N/A | |
| | | | Missing, n (%) | 0 (0.0%) | N/A | |
| 130 | f.6153.0_2_Categorical | Medication for cholesterol, blood pressure, diabetes, or take exogenous hormones: blood pressure medication | 1: yes | 44,200 (9.3%) | N/A | |
| | | | 0: no | 431,581 (90.7%) | N/A | |
| | | | Missing, n (%) | 0 (0.0%) | N/A | |
| 131 | f.6153.0_3_Categorical | Medication for cholesterol, blood pressure, diabetes, or take exogenous hormones: insulin | 1: yes | 1,979 (0.4%) | N/A | |
| | | | 0: no | 473,802 (99.6%) | N/A | |
| | | | Missing, n (%) | 0 (0.0%) | N/A | |
| 132 | f.6153.0_4_Categorical | Medication for cholesterol, blood pressure, diabetes, or take exogenous hormones: hormone replacement therapy | 1: yes | 19,314 (4.1%) | N/A | |
| | | | 0: no | 456,467 (95.9%) | N/A | |
| | | | Missing, n (%) | 0 (0.0%) | N/A | |
| 133 | f.6153.0_5_Categorical | Medication for cholesterol, blood pressure, diabetes, or take exogenous hormones: oral contraceptive pill or minipill | 1: yes | 6,942 (1.5%) | N/A | |
| | | | 0: no | 468,839 (98.5%) | N/A | |
| | | | Missing, n (%) | 0 (0.0%) | N/A | |
| 134 | f.6179.0_Categorical | Mineral and other dietary supplements | 1: yes | 202,825 (42.6%) | N/A | |
| | | | 0: no | 272,956 (57.4%) | N/A | |
| | | | Missing, n (%) | 0 (0.0%) | N/A | |
| 135 | MED_ANTIPLT_Categorical | Self-reported regular prescription medication interviewed by a trained nurse: antiplatelet | 1: yes | 52,204 (11.0%) | N/A | |
| | | | 0: no | 423,577 (89.0%) | N/A | |
| | | | Missing, n (%) | 0 (0.0%) | N/A | |
| 136 | MED_ANTIPSYCHO_Categorical | Self-reported regular prescription medication interviewed by a trained nurse: atypical antipsychotic | 1: yes | 1,399 (0.3%) | N/A | |
| | | | 0: no | 474,382 (99.7%) | N/A | |
| | | | Missing, n (%) | 0 (0.0%) | N/A | |

| INDEX | Variable | Description | Level / Statistic | UKB (n=475,781) | KoGES (n=4,553) | P-value (UKB vs KoGES) |
| --- | --- | --- | --- | --- | --- | --- |
| 137 | MED_ANTIDM_Categorical | Self-reported regular prescription medication interviewed by a trained nurse: diabetes antidiabetic | 1: yes | 13,468 (2.8%) | N/A | |
| | | | 0: no | 462,313 (97.2%) | N/A | |
| | | | Missing, n (%) | 0 (0.0%) | N/A | |
| 138 | MED_ANTIDM_CVD_BNF_Categorical | Self-reported regular prescription medication interviewed by a trained nurse: diabetes antidiabetic CV protective | 1: yes | 998 (0.2%) | N/A | |
| | | | 0: no | 474,783 (99.8%) | N/A | |
| | | | Missing, n (%) | 0 (0.0%) | N/A | |
| 139 | MED_INSULIN_Categorical | Self-reported regular prescription medication interviewed by a trained nurse: insulin | 1: yes | 4,251 (0.9%) | N/A | |
| | | | 0: no | 471,530 (99.1%) | N/A | |
| | | | Missing, n (%) | 0 (0.0%) | N/A | |
| 140 | MED_MEFORMIN_Categorical | Self-reported regular prescription medication interviewed by a trained nurse: metformin | 1: yes | 12,398 (2.6%) | N/A | |
| | | | 0: no | 463,383 (97.4%) | N/A | |
| | | | Missing, n (%) | 0 (0.0%) | N/A | |
| 141 | MED_ERECTILE_Categorical | Self-reported regular prescription medication interviewed by a trained nurse: erectile dysfunction | 1: yes | 2,339 (0.5%) | N/A | |
| | | | 0: no | 473,442 (99.5%) | N/A | |
| | | | Missing, n (%) | 0 (0.0%) | N/A | |
| 142 | MED_FEM_HORM_Categorical | Self-reported regular prescription medication interviewed by a trained nurse: female sex hormones | 1: yes | 20,075 (4.2%) | N/A | |
| | | | 0: no | 455,706 (95.8%) | N/A | |
| | | | Missing, n (%) | 0 (0.0%) | N/A | |
| 143 | MED_LIPID_Categorical | Self-reported regular prescription medication interviewed by a trained nurse: lipid regulating | 1: yes | 81,440 (17.1%) | N/A | |
| | | | 0: no | 394,341 (82.9%) | N/A | |
| | | | Missing, n (%) | 0 (0.0%) | N/A | |
| 144 | MED_STATIN_Categorical | Self-reported regular prescription medication interviewed by a trained nurse: statin | 1: yes | 63,952 (13.4%) | N/A | |
| | | | 0: no | 411,829 (86.6%) | N/A | |
| | | | Missing, n (%) | 0 (0.0%) | N/A | |
| 145 | MED_STEROID_Categorical | Self-reported regular prescription medication interviewed by a trained nurse: steroids | 1: yes | 5,155 (1.1%) | N/A | |
| | | | 0: no | 470,626 (98.9%) | N/A | |
| | | | Missing, n (%) | 0 (0.0%) | N/A | |

**Supplementary Table 2.** Model performance in internal and external validation

| Cohort | Evaluation set | RF | FRS | XGBoost | LR | Cox | RAIC |
|---|---|---|---|---|---|---|---|
| **(A) AUROC** | | | | | | | |
| UK Biobank | All samples (n = 95,156) | 0.737 (0.728–0.746) | 0.726 (0.718–0.735) | 0.753 (0.745–0.761) | 0.752 (0.744–0.760) | 0.755 (0.747–0.763) | 0.776 (0.768–0.784) |
| | P-value (vs RAIC) | <0.001 | <0.001 | <0.001 | <0.001 | <0.001 | Reference |
| | RAIC-defined retained set (n = 61,029) | 0.799 (0.790–0.808) | 0.781 (0.772–0.790) | 0.806 (0.797–0.814) | 0.805 (0.796–0.813) | 0.807 (0.799–0.816) | 0.824 (0.815–0.832) |
| | P-value (vs RAIC) | <0.001 | <0.001 | <0.001 | <0.001 | <0.001 | Reference |
| KoGES | All samples (n = 4,553) | 0.670 (0.605–0.736) | 0.656 (0.591–0.721) | 0.688 (0.624–0.751) | 0.679 (0.613–0.744) | 0.680 (0.616–0.745) | 0.702 (0.644–0.761) |
| | P-value (vs RAIC) | 0.145 | 0.023 | 0.347 | 0.159 | 0.191 | Reference |
| | RAIC-defined retained set (n = 2,866) | 0.726 (0.651–0.802) | 0.756 (0.686–0.827) | 0.744 (0.671–0.816) | 0.722 (0.647–0.798) | 0.726 (0.652–0.801) | 0.736 (0.665–0.808) |
| | P-value (vs RAIC) | 0.626 | 0.346 | 0.678 | 0.492 | 0.629 | Reference |
| **(B) AUPRC** | | | | | | | |
| UK Biobank | All samples (n = 95,156) | 0.086 (0.080–0.092) | 0.069 (0.065–0.073) | 0.092 (0.085–0.098) | 0.080 (0.076–0.085) | 0.083 (0.078–0.088) | 0.107 (0.100–0.115) |
| | P-value (vs RAIC) | <0.001 | <0.001 | <0.001 | <0.001 | <0.001 | Reference |
| | RAIC-defined retained set (n = 61,029) | 0.108 (0.100–0.117) | 0.085 (0.080–0.091) | 0.111 (0.103–0.121) | 0.101 (0.095–0.109) | 0.104 (0.097–0.111) | 0.129 (0.120–0.141) |
| | P-value (vs RAIC) | <0.001 | <0.001 | <0.001 | <0.001 | <0.001 | Reference |
| KoGES | All samples (n = 4,553) | 0.025 (0.018–0.037) | 0.028 (0.018–0.049) | 0.030 (0.020–0.048) | 0.028 (0.019–0.044) | 0.028 (0.019–0.043) | 0.031 (0.021–0.057) |
| | P-value (vs RAIC) | 0.136 | 0.444 | 0.670 | 0.376 | 0.356 | Reference |
| | RAIC-defined retained set (n = 2,866) | 0.029 (0.019–0.045) | 0.038 (0.023–0.069) | 0.035 (0.022–0.058) | 0.032 (0.019–0.054) | 0.031 (0.019–0.053) | 0.036 (0.021–0.076) |
| | P-value (vs RAIC) | 0.280 | 0.854 | 0.886 | 0.478 | 0.430 | Reference |
| **(C) Sensitivity at 90% specificity** | | | | | | | |
| UK Biobank | All samples (n = 95,156) | 0.330 (0.312–0.346) | 0.295 (0.276–0.310) | 0.342 (0.324–0.358) | 0.324 (0.306–0.341) | 0.346 (0.328–0.363) | 0.388 (0.369–0.405) |
| | P-value (vs RAIC) | <0.001 | <0.001 | <0.001 | <0.001 | <0.001 | Reference |
| | RAIC-defined retained set (n = 61,029) | 0.380 (0.356–0.405) | 0.326 (0.305–0.350) | 0.384 (0.362–0.405) | 0.387 (0.366–0.411) | 0.388 (0.366–0.410) | 0.449 (0.425–0.474) |
| | P-value (vs RAIC) | <0.001 | <0.001 | <0.001 | <0.001 | <0.001 | Reference |
| KoGES | All samples (n = 4,553) | 0.188 (0.098–0.302) | 0.203 (0.112–0.322) | 0.250 (0.148–0.361) | 0.203 (0.109–0.304) | 0.203 (0.109–0.304) | 0.234 (0.133–0.343) |
| | P-value (vs RAIC) | 0.484 | 0.654 | 0.786 | 0.580 | 0.580 | Reference |
| | RAIC-defined retained set (n = 2,866) | 0.231 (0.111–0.381) | 0.256 (0.125–0.400) | 0.333 (0.162–0.455) | 0.282 (0.128–0.412) | 0.256 (0.125–0.410) | 0.231 (0.086–0.371) |
| | P-value (vs RAIC) | 0.960 | 0.688 | 0.256 | 0.546 | 0.648 | Reference |

Values are estimates (95% CIs). P-values compare each model with RAIC in the same participants: two-sided paired DeLong tests for the AUROC and paired bootstrap resampling for the AUPRC and sensitivity at 90% specificity, without adjustment for multiple comparisons.

The AUPRC depends on the event rate; the AUPRC of a non-informative model equals the event rate (UKB all samples, 0.031; UKB RAIC-defined retained set, 0.032; KoGES all samples, 0.014; KoGES RAIC-defined retained set, 0.014).

Sensitivity at 90% specificity is the sensitivity at the point on the ROC curve at which specificity is 90%.

Abbreviations: AUPRC, area under the precision–recall curve; AUROC, area under the receiver-operating characteristic curve; CI, confidence interval; Cox, Cox proportional hazards model; FRS, Framingham Risk Score; KoGES, Korean Genome and Epidemiology Study; LR, logistic regression; RAIC, robust artificial intelligence framework to predict cardiovascular disease with incomplete data; RF, random forest; ROC, receiver-operating characteristic; UKB, UK Biobank; XGBoost, extreme gradient boosting.

**Supplementary Table 3.** AUROC and operating characteristics of comparative models in the RAIC-defined retained set and in equal-sized sets retained by each model’s own distance from its decision threshold (UKB internal validation set)

| Model | Metric | Retained by own distance | RAIC-defined retained set | Difference (95% CI) | P-value |
| --- | --- | --- | --- | --- | --- |
| Cox proportional hazards model | AUROC | 0.803 (0.794–0.813) | 0.807 (0.799–0.816) | 0.004 (0.000 to 0.008) | 0.038 |
| | Event rate in confident low-risk group | 0.88% (0.80–0.97) | 0.85% (0.77–0.93) | −0.04 (−0.10 to 0.03) | 0.28 |
| | PPV in confident high-risk group | 8.43% (8.11–8.72) | 8.48% (8.19–8.77) | 0.05 (−0.15 to 0.27) | 0.60 |
| | Proportion classified as low risk | 72.4% | 69.0% | −3.4 | |
| XGBoost | AUROC | 0.798 (0.789–0.807) | 0.806 (0.797–0.815) | 0.008 (0.004 to 0.011) | <0.001 |
| | Event rate in confident low-risk group | 0.85% (0.76–0.93) | 0.83% (0.75–0.91) | −0.02 (−0.09 to 0.06) | 0.64 |
| | PPV in confident high-risk group | 7.87% (7.61–8.12) | 8.54% (8.25–8.81) | 0.67 (0.47 to 0.86) | <0.001 |
| | Proportion classified as low risk | 66.9% | 69.1% | 2.3 | |
| Logistic regression | AUROC | 0.796 (0.787–0.805) | 0.805 (0.797–0.814) | 0.009 (0.006 to 0.013) | <0.001 |
| | Event rate in confident low-risk group | 0.80% (0.72–0.88) | 0.79% (0.71–0.87) | −0.01 (−0.08 to 0.05) | 0.71 |
| | PPV in confident high-risk group | 7.76% (7.50–8.04) | 7.99% (7.73–8.24) | 0.23 (0.03 to 0.42) | 0.022 |
| | Proportion classified as low risk | 66.9% | 66.4% | −0.5 | |

Coverage was fixed at 64.1% (n = 61,029). The RAIC-defined retained set comprised participants whose 94% credible interval from RAIC did not include RAIC’s decision threshold; for each comparative model, the same number of participants with predicted risks farthest from that model’s own decision threshold were retained. All metrics were calculated using the predictions of the comparative model.

Differences are RAIC-defined retained set minus retained by own distance; differences in event rate, PPV, and proportion are in percentage points. 95% CIs and P-values were obtained using paired bootstrap resampling.

AUROC does not depend on the decision threshold. The event rate in the confident low-risk group and the PPV in the confident high-risk group depend on the proportion classified as low risk, which differed between the two retained sets.

For the Cox proportional hazards model and logistic regression, decision thresholds were determined from tuning-set predictions of models refitted with the same code and applied to the predictions used in Supplementary Table 2 (correlation between the linear predictors of the original and refitted Cox models, 0.998).

Abbreviations: AUROC, area under the receiver-operating characteristic curve; CI, confidence interval; PPV, positive predictive value; RAIC, robust artificial intelligence framework to predict cardiovascular disease with incomplete data; UKB, UK Biobank; XGBoost, extreme gradient boosting.

**Supplementary Table 4.** Comparison of RAIC with guideline-recommended clinical risk scores

| Cohort | Evaluation set | PCE | PREVENT | SCORE2 | RAIC |
| --- | --- | --- | --- | --- | --- |
| UK Biobank | All samples (n = 95,156) | 0.746 (0.738–0.754) | 0.742 (0.734–0.750) | 0.740 (0.732–0.748) | 0.776 (0.768–0.784) |
| | P-value (vs RAIC) | <0.001 | <0.001 | <0.001 | Reference |
| | RAIC-defined retained set (n = 61,029) | 0.798 (0.789–0.807) | 0.798 (0.789–0.807) | 0.795 (0.786–0.804) | 0.824 (0.815–0.832) |
| | P-value (vs RAIC) | <0.001 | <0.001 | <0.001 | Reference |
| | All samples, 10-year CVD (n = 95,156) | 0.737 | 0.735 | 0.732 | 0.766 (0.761–0.772) |
| | P-value (vs RAIC) | <0.001 | <0.001 | <0.001 | Reference |
| KoGES | All samples (n = 4,553) | 0.698 (0.639–0.758) | N/A | 0.706 (0.648–0.764) | 0.702 (0.644–0.761) |
| | P-value (vs RAIC) | 0.789 | N/A | 0.818 | Reference |
| | RAIC-defined retained set (n = 2,866) | 0.749 (0.679–0.818) | N/A | 0.742 (0.673–0.811) | 0.736 (0.665–0.808) |
| | P-value (vs RAIC) | 0.522 | N/A | 0.787 | Reference |

Values are AUROCs (95% CIs). Unless otherwise specified, the outcome is 5-year incident CVD in the UKB and incident CVD at the follow-up examination approximately 6 years after baseline in the KoGES. P-values are from two-sided paired DeLong tests comparing each score with RAIC in the same participants.

All scores were developed to predict 10-year risk; they were evaluated for the 5-year outcome and, in the UKB, for incident CVD within 10 years after baseline (10-year CVD). Current smoking included smoking on most or all days or occasionally. Diabetes was defined as HbA1c ≥48 mmol/mol or use of antidiabetic medication, insulin, or metformin in the UKB, and as HbA1c ≥48 mmol/mol in the KoGES.

PCE: equations for White individuals were used for all participants except those of Black ethnicity, including KoGES participants.

PREVENT: base equation for 10-year total CVD, with eGFR calculated using the 2021 CKD-EPI creatinine equation; not calculated in the KoGES because statin use was not available.

SCORE2: low-risk region coefficients (SCORE2-OP for participants aged ≥70 years); diabetes was entered as a binary predictor as in the original SCORE2 equations, and SCORE2-Diabetes was not applied because age at diabetes diagnosis was not available.

Abbreviations: AUROC, area under the receiver-operating characteristic curve; CKD-EPI, Chronic Kidney Disease Epidemiology Collaboration; CVD, cardiovascular disease; eGFR, estimated glomerular filtration rate; KoGES, Korean Genome and Epidemiology Study; N/A, not available; PCE, pooled cohort equations; PREVENT, Predicting Risk of cardiovascular disease EVENTs; RAIC, robust artificial intelligence framework to predict cardiovascular disease with incomplete data; SCORE2, Systematic COronary Risk Evaluation 2; SCORE2-OP, SCORE2-Older Persons; UKB, UK Biobank.

**Supplementary Table 5.** Model performance according to data completeness in the UKB internal validation set

| Model | All samples (n = 95,156; 2,957 events) | Complete data (n = 26,994; 673 events) | P-value (vs RAIC) | At least one missing variable (n = 68,162; 2,284 events) | P-value (vs RAIC) |
| --- | --- | --- | --- | --- | --- |
| RF | 0.737 (0.728–0.746) | 0.741 (0.723–0.758) | <0.001 | 0.733 (0.723–0.743) | <0.001 |
| FRS | 0.726 (0.718–0.735) | 0.742 (0.726–0.759) | <0.001 | 0.720 (0.710–0.730) | <0.001 |
| XGBoost | 0.753 (0.745–0.761) | 0.768 (0.751–0.784) | 0.026 | 0.747 (0.737–0.757) | <0.001 |
| XGBoost (native missing-value handling) | 0.765 (0.757–0.773) | 0.769 (0.753–0.785) | 0.060 | 0.761 (0.752–0.771) | <0.001 |
| LR | 0.752 (0.744–0.760) | 0.772 (0.756–0.788) | 0.330 | 0.742 (0.733–0.752) | <0.001 |
| Cox | 0.755 (0.747–0.763) | 0.768 (0.751–0.785) | 0.057 | 0.748 (0.739–0.758) | <0.001 |
| RAIC | 0.776 (0.768–0.784) | 0.775 (0.759–0.791) | Reference | 0.774 (0.765–0.783) | Reference |

Values are AUROCs (95% CIs). P-values are from two-sided paired DeLong tests comparing each model with RAIC in the same participants. Values for all samples are identical to those in Supplementary Table 2.

Complete data indicates participants with no missing values in the input variables; participants with at least one missing variable were included in the other group. Missing values were imputed for the comparative models using multivariate imputation by chained equations, whereas RAIC used the incomplete data without imputation.

Because the two groups differed in characteristics, including the event rate, AUROCs should be compared between models within each group rather than across groups.

XGBoost (native missing-value handling) was trained and applied without imputation, using the built-in handling of missing values in XGBoost.

Abbreviations: AUROC, area under the receiver-operating characteristic curve; CI, confidence interval; Cox, Cox proportional hazards model; FRS, Framingham Risk Score; LR, logistic regression; RAIC, robust artificial intelligence framework to predict cardiovascular disease with incomplete data; RF, random forest; UKB, UK Biobank; XGBoost, extreme gradient boosting.

**Supplementary Table 6.** Model performance under a feature-constrained setting in the external validation

| Evaluation set | All available variables | Parsimonious features | P-value |
| --- | --- | --- | --- |
| All samples | 0.702 (0.644–0.761) | 0.678 (0.615–0.741) | 0.098 |
| RAIC-defined retained set | 0.736 (0.665–0.808) | 0.702 (0.625–0.780) | 0.530 |

Values are AUROCs (95% CIs) of RAIC in the KoGES, using all available variables or the 13 parsimonious features. P-values compare the two feature sets in the same participants.

Abbreviations: AUROC, area under the receiver-operating characteristic curve; CI, confidence interval; KoGES, Korean Genome and Epidemiology Study; RAIC, robust artificial intelligence framework to predict cardiovascular disease with incomplete data.

**Supplementary Table 7.** Comparison of transfer-learning strategies in the external validation

| Evaluation set | KoGES only | UKB only | UKB pretraining + fine-tuning on KoGES |
| --- | --- | --- | --- |
| All samples | 0.626 (0.557–0.694) | 0.674 (0.608–0.740) | 0.671 (0.613–0.729) |
| RAIC-defined retained set | 0.673 (0.563–0.783) | 0.694 (0.619–0.768) | 0.721 (0.619–0.824) |

Values are mean AUROCs (95% CIs) of RAIC across five test folds in the KoGES using the 13 parsimonious features. Identical test folds were used for all three training strategies.

Abbreviations: AUROC, area under the receiver-operating characteristic curve; CI, confidence interval; KoGES, Korean Genome and Epidemiology Study; RAIC, robust artificial intelligence framework to predict cardiovascular disease with incomplete data; UKB, UK Biobank.

**Supplementary Table 8.** Sensitivity analyses excluding participants with possible cardiovascular disease at baseline in the UKB internal validation set

| Participants excluded | n (events) | RAIC AUROC (95% CI) | RAIC − Cox (95% CI) | RAIC − XGBoost (95% CI) | RAIC − LR (95% CI) |
|---|---|---|---|---|---|
| **(A) UKB internal validation set** | | | | | |
| None | 95,156 (2,957) | 0.776 (0.768–0.783) | 0.021 (0.016–0.025) | 0.023 (0.019–0.027) | 0.024 (0.020–0.028) |
| Antiplatelet users | 84,894 (2,250) | 0.769 (0.760–0.779) | 0.021 (0.015–0.026) | 0.023 (0.018–0.028) | 0.025 (0.020–0.030) |
| Angina pectoris or chronic ischemic heart disease before baseline (ICD-10 I20, I25.0–I25.1) | 94,101 (2,810) | 0.771 (0.763–0.779) | 0.020 (0.015–0.025) | 0.022 (0.018–0.026) | 0.023 (0.019–0.028) |
| Events identified from self-reports at the baseline assessment | 95,114 (2,915) | 0.775 (0.767–0.783) | 0.020 (0.016–0.024) | 0.022 (0.018–0.027) | 0.024 (0.020–0.028) |
| All of the above | 84,469 (2,193) | 0.768 (0.760–0.778) | 0.020 (0.015–0.025) | 0.023 (0.018–0.027) | 0.024 (0.019–0.029) |
| **(B) RAIC-defined retained set** | | | | | |
| None | 61,029 (1,960) | 0.824 (0.816–0.832) | 0.016 (0.012–0.021) | 0.018 (0.014–0.022) | 0.019 (0.014–0.023) |
| Antiplatelet users | 53,992 (1,363) | 0.825 (0.814–0.835) | 0.014 (0.009–0.021) | 0.017 (0.012–0.022) | 0.019 (0.013–0.024) |
| Angina pectoris or chronic ischemic heart disease before baseline (ICD-10 I20, I25.0–I25.1) | 60,192 (1,822) | 0.820 (0.811–0.828) | 0.015 (0.010–0.021) | 0.016 (0.012–0.021) | 0.018 (0.014–0.023) |
| Events identified from self-reports at the baseline assessment | 60,996 (1,927) | 0.823 (0.814–0.832) | 0.016 (0.011–0.021) | 0.017 (0.013–0.022) | 0.018 (0.014–0.023) |
| All of the above | 53,710 (1,317) | 0.824 (0.813–0.835) | 0.013 (0.007–0.019) | 0.016 (0.011–0.021) | 0.018 (0.012–0.023) |

Values are AUROCs (95% CIs) for RAIC and differences in AUROC between RAIC and each comparative model (RAIC minus comparative model; 95% CIs) in the same participants. 95% CIs were obtained using stratified bootstrap resampling (1,000 replicates).

Antiplatelet users were participants using antiplatelet agents at baseline. Angina pectoris and chronic ischemic heart disease, which were not used to exclude participants with prevalent CVD, were identified from records dated before the baseline assessment. Events identified from self-reports at the baseline assessment were incident CVD events ascertained from self-reported medical conditions or operations at the baseline visit.

The RAIC-defined retained set comprised participants whose 94% credible interval from RAIC did not include RAIC’s decision threshold.

Abbreviations: AUROC, area under the receiver-operating characteristic curve; CI, confidence interval; Cox, Cox proportional hazards model; CVD, cardiovascular disease; ICD-10, International Classification of Diseases, 10th revision; LR, logistic regression; RAIC, robust artificial intelligence framework to predict cardiovascular disease with incomplete data; UKB, UK Biobank; XGBoost, extreme gradient boosting.

**Supplementary Table 9.** Diagnostic and procedure codes used to define cardiovascular disease (CVD) in the UK Biobank

| Outcome | Code type | Codes |
| --- | --- | --- |
| Coronary artery disease (CAD) | ICD-10 (diagnosis) | I21, I210, I211, I212, I213, I214, I219, I22, I220, I221, I228, I229, I23, I230, I231, I232, I233, I234, I235, I236, I238, I24, I240, I241, I248, I249, I252 |
| | ICD-9 (diagnosis) | 410, 411, 412, 4119, 4129, 4109 |
| | OPCS-4 (operation) | K40, K401, K402, K403, K404, K408, K409, K41, K411, K412, K413, K414, K418, K419, K42, K421, K422, K423, K424, K428, K429, K43, K431, K432, K433, K434, K438, K439, K44, K441, K442, K448, K449, K451, K452, K453, K454, K455, K456, K458, K459, K46, K461, K462, K463, K464, K465, K468, K469, K471, K491, K492, K493, K494, K498, K499, K501, K502, K504, K751, K752, K753, K754, K758, K759 |
| | Self-reported illness (f.20002) | 1075 (heart attack/myocardial infarction) |
| | Self-reported operation (f.20004) | 1095 (coronary angioplasty (ptca) +/- stent), 1070 (coronary artery bypass grafts (CABG)), 1523 (triple heart bypass) |
| Ischaemic stroke | ICD-10 (diagnosis) | I63, I633, I630, I635, I632, I639, I638, I693, I64 |
| | ICD-9 (diagnosis) | 4369 |
| | Self-reported illness (f.20002) | 1583 (ischaemic stroke) |
| Peripheral vascular disease | ICD-10 (diagnosis) | I700, I7000, I7001, I701, I702, I7020, I7021, I708, I7080, I709, I7090, I7091, I738, I739 |
| | ICD-9 (diagnosis) | 4400, 4401, 4402, 4408, 4409, 4438, 4439 |
| | OPCS-4 (operation) | L162, L163, L216, L251, L252, L293, L294, L295, L297, L311, L314, L371, L372, L373, L374, L391, L395, L412, L414, L431, L435, L451, L453, L454, L471, L474, L511, L512, L513, L514, L515, L516, L518, L521, L522, L541, L544, L548, L591, L592, L593, L594, L595, L596, L597, L598, L599, L601, L602, L603, L604, L608, L609, L631, L635, L639, L665, L667, L681, L682, L711, L717, X093, X094, X095 |
| | Self-reported illness (f.20002) | 1067 (peripheral vascular disease), 1087 (leg claudication / intermittent claudication), 1088 (arterial embolism) |
| | Self-reported operation (f.20004) | 1102 (leg artery bypass surgery), 1108 (leg artery angioplasty (+/- stent)), 1440 (amputation of leg) |
| Atrial fibrillation | ICD-10 (diagnosis) | I48, I480, I481, I482, I483, I484, I489 |
| | ICD-9 (diagnosis) | 4273 |
| | OPCS-4 (operation) | K571, K621, K622, K623, K624, X501, X502 |
| | Self-reported illness (f.20002) | 1471 (atrial fibrillation) |

CAD comprised myocardial infarction, coronary revascularization, and coronary death; angina pectoris (I20) and chronic ischemic heart disease other than old myocardial infarction (I25.0–I25.1) were not included.

The ICD-10 codes listed above were also applied to the primary and secondary causes of death in the death registry (data fields 40001 and 40002), with the date of death (data field 40000) used as the event date.

**Supplementary Table 10.** Definition of the cardiovascular disease (CVD) outcome in the KoGES

| CVD component | Baseline variable (A01) | Follow-up variable (A04) | Diagnosis-age variable | Source data file | Description |
| --- | --- | --- | --- | --- | --- |
| Myocardial infarction (MI) | A01_MI | A04_MI | A04_MIAG | MM2_07_disease_1 | Self-reported physician diagnosis of myocardial infarction |
| Coronary artery disease (CAD) | A01_CAD | A04_CAD | A04_CADAG | MM2_07_disease_1 | Self-reported physician diagnosis of coronary artery disease |
| Cerebrovascular accident (CEVA / stroke) | A01_CEVA | A04_CEVA | A04_CEVAAG | MM2_07_disease_2 | Self-reported physician diagnosis of cerebrovascular disease (stroke) |

Incident CVD was defined as CVD reported at the follow-up examination (A04), conducted approximately 6 years after the baseline examination (A01); participants who did not attend this examination were not included.

Cerebrovascular disease was not restricted to ischemic stroke, and atrial fibrillation and peripheral vascular disease were not assessed in the KoGES.

**Supplementary Table 11.** All variables and their categories used in this study

| INDEX | Variable | Description | Category | Data type | Label | KoGES source variable | Included in the parsimonious feature set (KoGES) |
|---|---|---|---|---|---|---|---|
| 1 | AGE_Continuous | Age | physical measures | Continuous | years | AGE | YES |
| 2 | SEX_Categorical | Sex | physical measures | Categorical | 0, female; 1, male | SEX | YES |
| 3 | SBP_Continuous | Systolic blood pressure | physical measures | Continuous | mmHg | SBP_L, SBP_R | YES |
| 4 | DBP_Continuous | Diastolic blood pressure | physical measures | Continuous | mmHg | DBP_L, DBP_R | YES |
| 5 | f.48.0.0_Continuous | Waist circumference | physical measures | Continuous | cm | WAIST | YES |
| 6 | f.30620.0.0_Continuous | Alanine aminotransferase | blood | Continuous | U/L | ALT_ORI | NO |
| 7 | f.30650.0.0_Continuous | Aspartate aminotransferase | blood | Continuous | U/L | AST_ORI | NO |
| 8 | f.30690.0.0_Continuous | Cholesterol | blood | Continuous | mmol/L | TCHL_ORI | NO |
| 9 | f.30700.0.0_Continuous | Creatinine | blood | Continuous | umol/L | CREATININE_ORI | YES |
| 10 | f.30710.0.0_Continuous | C-reactive protein | blood | Continuous | mg/L | CRP | NO |
| 11 | f.30730.0.0_Continuous | Gamma glutamyltransferase | blood | Continuous | U/L | R_GTP_ORI | NO |
| 12 | f.30750.0.0_Continuous | HbA1c | blood | Continuous | mmol/mol | HBA1C | NO |
| 13 | f.30760.0.0_Continuous | HDL cholesterol | blood | Continuous | mmol/L | HDL_ORI | NO |
| 14 | f.30840.0.0_Continuous | Total bilirubin | blood | Continuous | umol/L | TOTBIL | YES |
| 15 | f.30870.0.0_Continuous | Triglycerides | blood | Continuous | mmol/L | TRIGLY_ORI | NO |
| 16 | f.30000.0.0_Continuous | White blood cell (leukocyte) count | blood | Continuous | 10^9 cells/Litre | WBC_B_ORI | YES |
| 17 | f.30010.0.0_Continuous | Red blood cell (erythrocyte) count | blood | Continuous | 10^12 cells/Litre | RBC_B_ORI | YES |
| 18 | f.30020.0.0_Continuous | Haemoglobin concentration | blood | Continuous | grams/decilitre | HB_ORI | YES |
| 19 | f.30030.0.0_Continuous | Haematocrit percentage | blood | Continuous | percent | HCT_ORI | YES |
| 20 | f.30080.0.0_Continuous | Platelet count | blood | Continuous | 10^9 cells/Litre | PLAT_ORI | YES |
| 21 | f.30510.0.0_Continuous | Creatinine (enzymatic) in urine | urine | Continuous | micromole/L | CREATINE_U | NO |
| 22 | f.1239.0.0_Categorical | Current tobacco smoking | smoking | Categorical | 0, no; 1, yes on most or all days; 2, only occasionally | MM2_03_SMOKE | NO |
| 23 | f.1249.0.0_Categorical | Past tobacco smoking | smoking | Categorical | 1, smoked on most or all days; 2, smoked occasionally; 3, just tried once or twice | MM2_03_SMOKE | NO |
| 24 | MED_ANTIHYP_Categorical | Self-reported regular prescription medication interviewed by a trained nurse | medication | Categorical | (Antihypertensive drugs) 0, no; 1, yes | MM2_05_drug_1 | YES |
| 25 | RACE_Categorical | Ethnic background | physical measures | Categorical | 1, white; 2, mixed; 3, asian; 4, black; 5, Chinese; 6, others | | |
| 26 | f.21001.0.0_Continuous | BMI | physical measures | Continuous | kg/m2 | | |
| 27 | f.30610.0.0_Continuous | Alkaline phosphatase | blood | Continuous | U/L | | |
| 28 | f.30640.0.0_Continuous | Apolipoprotein B | blood | Continuous | g/L | | |
| 29 | f.30670.0.0_Continuous | Urea | blood | Continuous | mmol/L | | |

| INDEX | Variable | Description | Category | Data type | Label | KoGES source variable | Included in the parsimonious feature set (KoGES) |
|---|---|---|---|---|---|---|---|
| 30 | f.30720.0.0_Continuous | Cystatin C | blood | Continuous | mg/L | | |
| 31 | f.30740.0.0_Continuous | Fasting blood glucose | blood | Continuous | mmol/L | | |
| 32 | f.30770.0.0_Continuous | IGF-1 | blood | Continuous | nmol/L | | |
| 33 | f.30780.0.0_Continuous | LDL direct | blood | Continuous | mmol/L | | |
| 34 | f.30880.0.0_Continuous | Urate | blood | Continuous | umol/L | | |
| 35 | f.30040.0.0_Continuous | Mean corpuscular volume | blood | Continuous | femtolitres | | |
| 36 | f.30050.0.0_Continuous | Mean corpuscular haemoglobin | blood | Continuous | picograms | | |
| 37 | f.30060.0.0_Continuous | Mean corpuscular haemoglobin concentration | blood | Continuous | grams/decilitre | | |
| 38 | f.30070.0.0_Continuous | Red blood cell (erythrocyte) distribution width | blood | Continuous | percent | | |
| 39 | f.30090.0.0_Continuous | Platelet crit | blood | Continuous | percent | | |
| 40 | f.30100.0.0_Continuous | Mean platelet (thrombocyte) volume | blood | Continuous | femtolitres | | |
| 41 | f.30110.0.0_Continuous | Platelet distribution width | blood | Continuous | percent | | |
| 42 | f.30120.0.0_Continuous | Lymphocyte count | blood | Continuous | 10^9 cells/Litre | | |
| 43 | f.30130.0.0_Continuous | Monocyte count | blood | Continuous | 10^9 cells/Litre | | |
| 44 | f.30140.0.0_Continuous | Neutrophill count | blood | Continuous | 10^9 cells/Litre | | |
| 45 | f.30150.0.0_Continuous | Eosinophill count | blood | Continuous | 10^9 cells/Litre | | |
| 46 | f.30160.0.0_Continuous | Basophill count | blood | Continuous | 10^9 cells/Litre | | |
| 47 | f.30170.0.0_Continuous | Nucleated red blood cell count | blood | Continuous | 10^9 cells/Litre | | |
| 48 | f.30180.0.0_Continuous | Lymphocyte percentage | blood | Continuous | percent | | |
| 49 | f.30190.0.0_Continuous | Monocyte percentage | blood | Continuous | percent | | |
| 50 | f.30200.0.0_Continuous | Neutrophill percentage | blood | Continuous | percent | | |
| 51 | f.30210.0.0_Continuous | Eosinophill percentage | blood | Continuous | percent | | |
| 52 | f.30220.0.0_Continuous | Basophill percentage | blood | Continuous | percent | | |
| 53 | f.30240.0.0_Continuous | Reticulocyte percentage | blood | Continuous | percent | | |
| 54 | f.30250.0.0_Continuous | Reticulocyte count | blood | Continuous | 10^12 cells/Litre | | |
| 55 | f.30260.0.0_Continuous | Mean reticulocyte volume | blood | Continuous | femtolitres | | |
| 56 | f.30270.0.0_Continuous | Mean sphered cell volume | blood | Continuous | femtolitres | | |
| 57 | f.30280.0.0_Continuous | Immature reticulocyte fraction | blood | Continuous | ratio | | |
| 58 | f.30290.0.0_Continuous | High light scatter reticulocyte percentage | blood | Continuous | percent | | |
| 59 | f.30300.0.0_Continuous | High light scatter reticulocyte count | blood | Continuous | 10^12 cells/Litre | | |
| 60 | f.30520.0.0_Continuous | Potassium in urine | urine | Continuous | millimole/L | | |
| 61 | f.30530.0.0_Continuous | Sodium in urine | urine | Continuous | millimole/L | | |

| INDEX | Variable | Description | Category | Data type | Label | KoGES source variable | Included in the parsimonious feature set (KoGES) |
|---|---|---|---|---|---|---|---|
| 62 | f.1558.0.0_Categorical | Alcohol intake frequency. | alcohol | Categorical | 1, daily or almost daily; 2, three or four times a week; 3, once or twice a week; 4, one to three times a month; 5, special occasions only; 6, never | | |
| 63 | f.1628.0.0_Categorical | Alcohol intake versus 10 years previously | alcohol | Categorical | 1, more nowadays; 2, about the same; 3, less nowadays | | |
| 64 | f.20117.0.0_Categorical | Alcohol drinker status | alcohol | Categorical | 0, never; 1, previous; 2, current | | |
| 65 | f.1259.0.0_Categorical | Smoking/smokers in household | smoking | Categorical | 0, no; 1, yes one household member smokes; 2, yes more than one household member smokes | | |
| 66 | f.1269.0.0_Integer | Exposure to tobacco smoke at home | smoking | Continuous | hours/week | | |
| 67 | f.1279.0.0_Integer | Exposure to tobacco smoke outside home | smoking | Continuous | hours/week | | |
| 68 | f.1299.0.0_Integer | Salad / raw vegetable intake | diet | Continuous | tablespoons/day | | |
| 69 | f.1329.0.0_Categorical | Oily fish intake | diet | Categorical | 0, never; 1, less than once a week; 2, once a week; 3, 2-4 times a week; 4, 5-6 times a week; 5, once or more daily | | |
| 70 | f.1349.0.0_Categorical | Processed meat intake | diet | Categorical | 0, never; 1, less than once a week; 2, once a week; 3, 2-4 times a week; 4, 5-6 times a week; 5, once or more daily | | |
| 71 | f.1359.0.0_Categorical | Poultry intake | diet | Categorical | 0, never; 1, less than once a week; 2, once a week; 3, 2-4 times a week; 4, 5-6 times a week; 5, once or more daily | | |
| 72 | f.1369.0.0_Categorical | Beef intake | diet | Categorical | 0, never; 1, less than once a week; 2, once a week; 3, 2-4 times a week; 4, 5-6 times a week; 5, once or more daily | | |
| 73 | f.1379.0.0_Categorical | Lamb/mutton intake | diet | Categorical | 0, never; 1, less than once a week; 2, once a week; 3, 2-4 times a week; 4, 5-6 times a week; 5, once or more daily | | |
| 74 | f.1389.0.0_Categorical | Pork intake | diet | Categorical | 0, never; 1, less than once a week; 2, once a week; 3, 2-4 times a week; 4, 5-6 times a week; 5, once or more daily | | |
| 75 | f.1408.0.0_Categorical | Cheese intake | diet | Categorical | 1, never/rarely; 2, sometimes; 3, usually; 4, always | | |

| INDEX | Variable | Description | Category | Data type | Label | KoGES source variable | Included in the parsimonious feature set (KoGES) |
|---|---|---|---|---|---|---|---|
| 76 | f.1478.0.0_Categorical | Salt added to food | diet | Categorical | 1, never/rarely; 2, sometimes; 3, usually; 4, always | | |
| 77 | f.1488.0.0_Integer | Tea intake | diet | Continuous | cups/day | | |
| 78 | f.1528.0.0_Integer | Water intake | diet | Continuous | glasses/day | | |
| 79 | f.1538.0.0_Categorical | Major dietary changes in the last 5 years | diet | Categorical | 0, no; 1, yes because of illness; 2, yes because of other reasons | | |
| 80 | f.1160.0.0_Integer | Sleep duration | sleep | Continuous | hours/day | | |
| 81 | f.1170.0.0_Categorical | Getting up in morning | sleep | Categorical | 1, not at all easy; 2, not very easy; 3, fairly easy; 4, very easy | | |
| 82 | f.1180.0.0_Categorical | Morning/evening person (chronotype) | sleep | Categorical | 1, definitely a 'morning' person; 2, more a 'morning' than 'evening' person; 3, more an 'evening' than a 'morning' person; 4, definitely an 'evening' person | | |
| 83 | f.1190.0.0_Categorical | Nap during day | sleep | Categorical | 1, never/rarely; 2, sometimes; 3, usually | | |
| 84 | f.1200.0.0_Categorical | Sleeplessness / insomnia | sleep | Categorical | 1, never/rarely; 2, sometimes; 3, usually | | |
| 85 | f.1210.0.0_Categorical | Snoring | sleep | Categorical | 1, yes; 2, no | | |
| 86 | f.1220.0.0_Categorical | Daytime dozing / sleeping | sleep | Categorical | 0, never/rarely; 1, sometimes; 2, often; 3, all of the time | | |
| 87 | f.864.0.0_Integer | Number of days/week walked 10+ minutes | physical activity | Continuous | days/week | | |
| 88 | f.874.0.0_Integer | Duration of walks | physical activity | Continuous | minutes/day | | |
| 89 | f.884.0.0_Integer | Number of days/week of moderate physical activity 10+ minutes | physical activity | Continuous | days/week | | |
| 90 | f.904.0.0_Integer | Number of days/week of vigorous physical activity 10+ minutes | physical activity | Continuous | days/week | | |
| 91 | f.924.0.0_Categorical | Usual walking pace | physical activity | Categorical | 1, slow; 2, steady average; 3, brisk | | |
| 92 | f.943.0.0_Categorical | Frequency of stair climbing in last 4 weeks | physical activity | Categorical | 0, none; 1, 1-5 times a day; 2, 6-10 times a day; 3, 11-15 times a day; 4, 16-20 times a day; 5, more than 20 times a day | | |
| 93 | f.6164.0_1_Categorical | Types of physical activity in last 4 weeks | physical activity | Categorical | (Walking for pleasure (not as a means of transport)) 0, no; 1, yes | | |
| 94 | f.6164.0_2_Categorical | Types of physical activity in last 4 weeks | physical activity | Categorical | (Other exercises (eg: swimming, cycling, keep fit, bowling)) 0, no; 1, yes | | |
| 95 | f.6164.0_3_Categorical | Types of physical activity in last 4 weeks | physical activity | Categorical | (Strenuous sports) 0, no; 1, yes | | |

| INDEX | Variable | Description | Category | Data type | Label | KoGES source variable | Included in the parsimonious feature set (KoGES) |
| --- | --- | --- | --- | --- | --- | --- | --- |
| 96 | f.6164.0_4_Categorical | Types of physical activity in last 4 weeks | physical activity | Categorical | (Light DIY (eg: pruning, watering the lawn)) 0, no; 1, yes | | |
| 97 | f.6164.0_5_Categorical | Types of physical activity in last 4 weeks | physical activity | Categorical | (Heavy DIY (eg: weeding, lawn mowing, carpentry, digging)) 0, no; 1, yes | | |
| 98 | f.134.0.0_Categorical | Number of self-reported cancers | self_reported_medical_conditions | Categorical | (Count) 0 to 6 | | |
| 99 | f.135.0.0_Integer | Number of self-reported non-cancer illnesses | self_reported_medical_conditions | Continuous | count | | |
| 100 | f.136.0.0_Integer | Number of operations, self-reported | self_reported_medical_conditions | Continuous | count | | |
| 101 | f.137.0.0_Integer | Number of treatments/medications taken | self_reported_medical_conditions | Continuous | count | | |
| 102 | f.2178.0.0_Categorical | Overall health rating | self_reported_medical_conditions | Categorical | 1, excellent; 2, good; 3, fair; 4, poor | | |
| 103 | f.2188.0.0_Categorical | Long-standing illness, disability or infirmity | self_reported_medical_conditions | Categorical | 1, yes; 0, no | | |
| 104 | f.2306.0.0_Categorical | Weight change compared with 1 year ago | self_reported_medical_conditions | Categorical | 0, no - weigh about the same; 2, yes - gained weight; 3, yes - lost weight | | |
| 105 | f.2463.0.0_Categorical | Fractured/broken bones in last 5 years | self_reported_medical_conditions | Categorical | 0, never; 1, previous; 2, current | | |
| 106 | f.6159.0_1_Categorical | Pain type(s) experienced in last month | self_reported_medical_conditions | Categorical | (Headache) 0, no; 1, yes | | |
| 107 | f.6159.0_2_Categorical | Pain type(s) experienced in last month | self_reported_medical_conditions | Categorical | (Facial pain) 0, no; 1, yes | | |
| 108 | f.6159.0_3_Categorical | Pain type(s) experienced in last month | self_reported_medical_conditions | Categorical | (Neck or shoulder pain) 0, no; 1, yes | | |
| 109 | f.6159.0_4_Categorical | Pain type(s) experienced in last month | self_reported_medical_conditions | Categorical | (Back pain) 0, no; 1, yes | | |
| 110 | f.6159.0_5_Categorical | Pain type(s) experienced in last month | self_reported_medical_conditions | Categorical | (Stomach or abdominal pain) 0, no; 1, yes | | |
| 111 | f.6159.0_6_Categorical | Pain type(s) experienced in last month | self_reported_medical_conditions | Categorical | (Hip pain) 0, no; 1, yes | | |
| 112 | f.6159.0_7_Categorical | Pain type(s) experienced in last month | self_reported_medical_conditions | Categorical | (Knee pain) 0, no; 1, yes | | |
| 113 | f.6159.0_8_Categorical | Pain type(s) experienced in last month | self_reported_medical_conditions | Categorical | (Pain all over the body) 0, no; 1, yes | | |
| 114 | ICD_BLD_Categorical | Diagnoses | morbidity | Categorical | (Blood disorders) 0, no; 1, yes | | |

| INDEX | Variable | Description | Category | Data type | Label | KoGES source variable | Included in the parsimonious feature set (KoGES) |
| --- | --- | --- | --- | --- | --- | --- | --- |
| 115 | ICD_CANCER_Categorical | Diagnoses | morbidity | Categorical | (Cancer) 0, no; 1, yes | | |
| 116 | ICD_MET_Categorical | Diagnoses | morbidity | Categorical | (Metabolic disorders) 0, no; 1, yes | | |
| 117 | ICD_MENTAL_Categorical | Diagnoses | morbidity | Categorical | (Mental disorders) 0, no; 1, yes | | |
| 118 | ICD_NEURO_Categorical | Diagnoses | morbidity | Categorical | (Neurologic disorders) 0, no; 1, yes | | |
| 119 | ICD_RESP_Categorical | Diagnoses | morbidity | Categorical | (Respiratory diseases) 0, no; 1, yes | | |
| 120 | ICD_GASTRO_Categorical | Diagnoses | morbidity | Categorical | (Gastrointestinal diseases) 0, no; 1, yes | | |
| 121 | ICD_CIRC_Categorical | Diagnoses | morbidity | Categorical | (Circulatory diseases) 0, no; 1, yes | | |
| 122 | ICD_RENAL_Categorical | Diagnoses | morbidity | Categorical | (Renal diseases) 0, no; 1, yes | | |
| 123 | ICD_AIM_Categorical | Diagnoses | morbidity | Categorical | (Autoimmune diseases) 0, no; 1, yes | | |
| 124 | f.6155.0_Categorical | Vitamin and mineral supplements | medication | Categorical | (Any vitamin and mineral supplements) 0, no; 1, yes | | |
| 125 | f.6177.0_1_Categorical | Medication for cholesterol, blood pressure or diabetes | medication | Categorical | (Cholesterol lowering medication) 0, no; 1, yes | | |
| 126 | f.6177.0_2_Categorical | Medication for cholesterol, blood pressure or diabetes | medication | Categorical | (Blood pressure medication) 0, no; 1, yes | | |
| 127 | f.6177.0_3_Categorical | Medication for cholesterol, blood pressure or diabetes | medication | Categorical | (Insulin) 0, no; 1, yes | | |
| 128 | f.6154.0_Categorical | Medication for pain relief, constipation, heartburn | medication | Categorical | (Any) 0, no; 1, yes | | |
| 129 | f.6153.0_1_Categorical | Medication for cholesterol, blood pressure, diabetes, or take exogenous hormones | medication | Categorical | (Cholesterol lowering medication) 0, no; 1, yes | | |
| 130 | f.6153.0_2_Categorical | Medication for cholesterol, blood pressure, diabetes, or take exogenous hormones | medication | Categorical | (Blood pressure medication) 0, no; 1, yes | | |
| 131 | f.6153.0_3_Categorical | Medication for cholesterol, blood pressure, diabetes, or take exogenous hormones | medication | Categorical | (Insulin) 0, no; 1, yes | | |
| 132 | f.6153.0_4_Categorical | Medication for cholesterol, blood pressure, diabetes, or take exogenous hormones | medication | Categorical | (Hormone replacement therapy) 0, no; 1, yes | | |
| 133 | f.6153.0_5_Categorical | Medication for cholesterol, blood pressure, diabetes, or take exogenous hormones | medication | Categorical | (Oral contraceptive pill or minipill) 0, no; 1, yes | | |
| 134 | f.6179.0_Categorical | Mineral and other dietary supplements | medication | Categorical | (Any) 0, no; 1, yes | | |
| 135 | MED_ANTIPLT_Categorical | Self-reported regular prescription medication interviewed by a trained nurse | medication | Categorical | (Antiplatelet) 0, no; 1, yes | | |
| 136 | MED_ANTIPSYCHO_Categorical | Self-reported regular prescription medication interviewed by a trained nurse | medication | Categorical | (Atypical antipsychotic) 0, no; 1, yes | | |

| INDEX | Variable | Description | Category | Data type | Label | KoGES source variable | Included in the parsimonious feature set (KoGES) |
| --- | --- | --- | --- | --- | --- | --- | --- |
| 137 | MED_ANTIDM_Categorical | Self-reported regular prescription medication interviewed by a trained nurse | medication | Categorical | (Diabetes antidiabetic) 0, no; 1, yes | | |
| 138 | MED_ANTIDM_CVD_BNF_Categorical | Self-reported regular prescription medication interviewed by a trained nurse | medication | Categorical | (Diabetes antidiabetic CV protective) 0, no; 1, yes | | |
| 139 | MED_INSULIN_Categorical | Self-reported regular prescription medication interviewed by a trained nurse | medication | Categorical | (Insulin) 0, no; 1, yes | | |
| 140 | MED_MEFORMIN_Categorical | Self-reported regular prescription medication interviewed by a trained nurse | medication | Categorical | (Metformin) 0, no; 1, yes | | |
| 141 | MED_ERECTILE_Categorical | Self-reported regular prescription medication interviewed by a trained nurse | medication | Categorical | (Erectile dysfunction) 0, no; 1, yes | | |
| 142 | MED_FEM_HORM_Categorical | Self-reported regular prescription medication interviewed by a trained nurse | medication | Categorical | (Female sex hormones) 0, no; 1, yes | | |
| 143 | MED_LIPID_Categorical | Self-reported regular prescription medication interviewed by a trained nurse | medication | Categorical | (Lipid regulating) 0, no; 1, yes | | |
| 144 | MED_STATIN_Categorical | Self-reported regular prescription medication interviewed by a trained nurse | medication | Categorical | (Statin) 0, no; 1, yes | | |
| 145 | MED_STEROID_Categorical | Self-reported regular prescription medication interviewed by a trained nurse | medication | Categorical | (Steroids) 0, no; 1, yes | | |
